# Integrated genomic and transcriptomic profiling of advanced early-onset colorectal cancer

**DOI:** 10.64898/2026.12.14.26369294

**Authors:** Erika Zuljan, Shuba Varshini Alampalli, Oğuz Şerbetci, Eric Blanc, Bruno Köhler, Rene-Filip Jackstadt, Jens Siveke, Melanie Boerries, Christian H. Brandts, Frederick Klauschen, Thomas Kindler, Klaus Schulze-Osthoff, Sebastian Lange, Ulrich Keller, Dominik Paul Modest, Sebastian Stintzing, Ulrich Keilholz, Hanno Glimm, Daniel Hübschmann, Peter Horak, Stefan Fröhling, Nils Blüthgen, Alena Annbalou Hasenburg, Ulf Leser, Dieter Beule, Ivan Jelas, Damian T. Rieke, Manuela Benary

## Abstract

**Background:** Incidence rates of sporadic colorectal cancer in young adults (early-onset, EO-CRC) are rising in high-income countries. The underlying causes and molecular profiles of EO-CRC remain insufficiently defined.

**Methods:** We analyzed RNA-sequencing and whole-exome or whole-genome sequencing data in a large cohort of recurrent/metastatic, early-onset and almost exclusively sporadic colorectal cancer patients enrolled in a national precision oncology program (NCT/DKTK MASTER). Three published CRC sequencing cohorts (n=597, n=1063, n=1099) were used to compare the molecular landscape of EO-CRC (n=169) with late-onset colorectal cancer (LO-CRC, n=1681).

**Results:** No major differences between MSS-EO-CRC and MSS-LO-CRC were observed with regards to mutational profiles, tumor mutational burden, copy number alterations and gene expression profiles, including consensus molecular subtypes. Mutational signatures revealed a prevalence in mutational signatures related to ageing and damage by ROS in both EO-CR and LO-CRC cohort, while other signatures such as SBS8, SBS17 and SBS93 were enriched in EO-CRC. In-depth analyses revealed distinct clonality patterns in TP53 mutations, with more frequent subclonal TP53 mutations in LO-CRC and more clonal TP53 mutations in EO-CRC. Similarly, the loss of chromosome 17, including TP53, appeared to be a preferentially early event in EO-CRC. Furthermore, significantly higher ploidy and a higher proportion of homologous recombination deficiency (HRD)-positive and whole-genome duplication (WGD)-positive tumors were observed in EO-CRC.

**Conclusion:** In conclusion, EO-CRC and LO-CRC exhibit largely similar molecular profiles. In-depth analyses suggest differences in the carcinogenic sequence with TP53-alterations as founding events in EO-CRC, which also more frequently exhibits features of enhanced chromosomal instability, including higher ploidy, increased WGD, and more frequent HRD-like alterations.

## Background

The incidence of early-onset colorectal cancer (EO-CRC), usually defined as colorectal cancer diagnosed before 50 years of age, is rising rapidly across multiple countries and has drawn attention as a public health problem. Large international analyses indicate that EO-CRC is not a uniform entity, but rather a heterogeneous group ^1–8^.

EO-CRC frequently presents at an advanced or metastatic stage at diagnosis with an enrichment of left-sided primary tumors. Additionally, some cohorts have reported worse overall survival ^2,4–6^.

Inherited predisposition represents an important component of EO-CRC biology ^4,6^. Germline studies have shown that pathogenic variants in cancer susceptibility genes are enriched in EO-CRC, particularly in mismatch repair genes associated with Lynch syndrome, but also in other hereditary cancer genes ^9,10^. Nevertheless, large international analyses indicate that the majority of newly diagnose EO-CRC cases are attributable to sporadic disease, despite some heterogeneity in subgroups ^1–4,6^. Beyond inherited predisposition, several modifiable exposures have been implicated in EO-CRC, although their contribution to the rising incidence remains incompletely defined. Systematic reviews and epidemiological studies support associations with metabolic syndrome, alcohol consumption, smoking, sedentary lifestyle, Western diet, red or processed meat intake and sugar-sweetened beverages as well as exposition to pesticides ^2,11–13^. Consistent with this, global burden analyses show an increasing CRC burden attributable to high body-mass index and high fasting plasma glucose, supporting a multifactorial model in which metabolic and lifestyle exposures interact with inherited susceptibility and somatic tumor evolution ^14^. Inflammatory bowel disease should also be considered in this context, as it is an established risk condition for colorectal carcinogenesis in younger adults, although it accounts for only a minority of EO-CRC cases overall ^15^.

The oncogenesis of sporadic colorectal carcinoma is explained by an adenoma-to-carcinoma sequence of stepwise alterations in *APC* and *RAS* followed by *TP53* inactivation as first described by Fearon and Vogelstein ^16^. Recent large-scale sequencing studies ^5,17,18^ suggest that EO-CRC shares the majority of canonical driver events with average-onset disease yet also displays recurrent age-associated differences that point to some biological heterogeneity. Several cohorts have reported lower frequencies of BRAF-altered and hypermutated tumors in EO-CRC, whereas TP53 alterations, copy-number complexity, and selected amplifications were enriched in subsets of younger patients ^17–19^. Importantly, recent multicohort analyses indicate that these differences depend strongly on the molecular context, particularly the hypermutation status, arguing against the notion that EO-CRC constitutes a single genomic subtype ^17^. Instead, EO-CRC likely encompasses multiple routes of tumorigenesis, including hereditary mismatch repair-deficient cancers, chromosomal instability-driven tumors, and cancers shaped by distinct mutational processes ^5,17,18^.

A recent whole-genome analysis of mutational signatures has shown that age-associated differences in colorectal cancer are linked not only to host genetics but also to exogenous and endogenous mutagenic processes ^20^. In particular, enrichment of bacterial colibactin-associated signatures in early-onset tumors provides a plausible molecular connection between early-life microbial exposures and subsequent colorectal carcinogenesis ^20^.

The tumor-associated microbiome adds an important complementary layer to EO-CRC biology. Analyses of tumor and stool metagenomes have shown that EO-CRC is associated with distinct microbial profiles, while sharing several CRC-associated taxa with later-onset disease ^21–23^. Microbial features may track tumor location, progression, and metastatic evolution ^24,25^. Importantly, genotoxic bacterial mechanisms, particularly pks+ Escherichia coli and colibactin-associated mutagenesis, provide a plausible biological link between mucosal microbial exposures and somatic alterations in EO-CRC ^24,26^.

Despite these advances, current evidence remains inconclusive. Much of the available literature is derived from single-layer profiling, retrospective series, or cohorts enriched for localized disease, which limits the ability to resolve how genomic alterations, transcriptional states, and tumor microenvironmental programs interact in clinically relevant settings. This also constrains current understanding of EO-CRC etiology and tumor evolution, since the molecular events that initiate early carcinogenesis and shape progression to advanced disease remain incompletely defined. In particular, multi-omics datasets from well-annotated cohorts with advanced and metastatic EO-CRC remain scarce, even though this disease stage is most directly linked to systemic treatment decisions, resistance mechanisms, and patient outcome. Additional integrative studies across independent cohorts are therefore needed to define robust molecular subclasses, identify biologically meaningful vulnerabilities, and clarify whether EO-CRC harbors age-associated features that may inform therapeutic stratification beyond conventional clinicopathologic variables.

In this study, we analyzed a cohort of 169 patients with advanced, metastatic early-onset colorectal cancer (EO-CRC) from the MASTER precision oncology program. The aim was to compare the genomic and transcriptomic landscape of advanced EO-CRC with standard-onset/LO-CRC in order to identify age-associated molecular features, reconstruct differences in tumor evolution, and determine whether EO-CRC harbors genomic or transcriptomic programs that may inform biological understanding and future therapeutic stratification. Additionally, we analysed the metagenome of EO-CRC: methods and results of this analysis can be seen in the Supplements.

## Methods

### Patient identification

Patients with colorectal cancer from the multicentric national DKFZ/NCT/DKTK MASTER (Molecularly Aided Stratification for Tumor Eradication Research, Clinicaltrials ID NCT05852522) molecular tumor profiling program were included in the analysis. MASTER inclusion criteria at the time of patient inclusion were advanced, hard-to-treat solid tumors of a rare histology or younger age (<51 y), and available fresh-frozen tumor tissue. The MASTER program was approved by ethics committees at all participating sites and written informed consent was obtained from all participants (Ethics Committee Medical Faculty Heidelberg, Germany, S-266/2011).

### Exome, genome, and bulk RNA seq sequencing

Tumor DNA and RNA and matched-blood DNA were isolated for whole-exome sequencing (WES), whole-genome sequencing (WGS), where available, and bulk RNA sequencing. WES and RNA-seq were performed as previously described ^27^.

### Exome, genome and bulk RNAseq data processing

WES and WGS reads were aligned to GRCh38 using BWA-MEM/BWA-MEM2. RNA-seq reads were quantified using Salmon against GENCODE v36. Expression was represented as transcripts per million (TPM) or variance-stabilized counts using DESeq2^28^, as appropriate.

### Retrieval of public datasets

Public CRC comparison datasets included TCGA-COAD/READ (n=597; GDC), Nunes et al. (n=1,063; ENA) ^29^ and the metastatic CRC cohort from Yaeger et al. ^30^ (n=1,099; cBioPortal). Dataset-specific processing and data availability are detailed in Figure 1D and supp. Methods.

**Figure 1.**
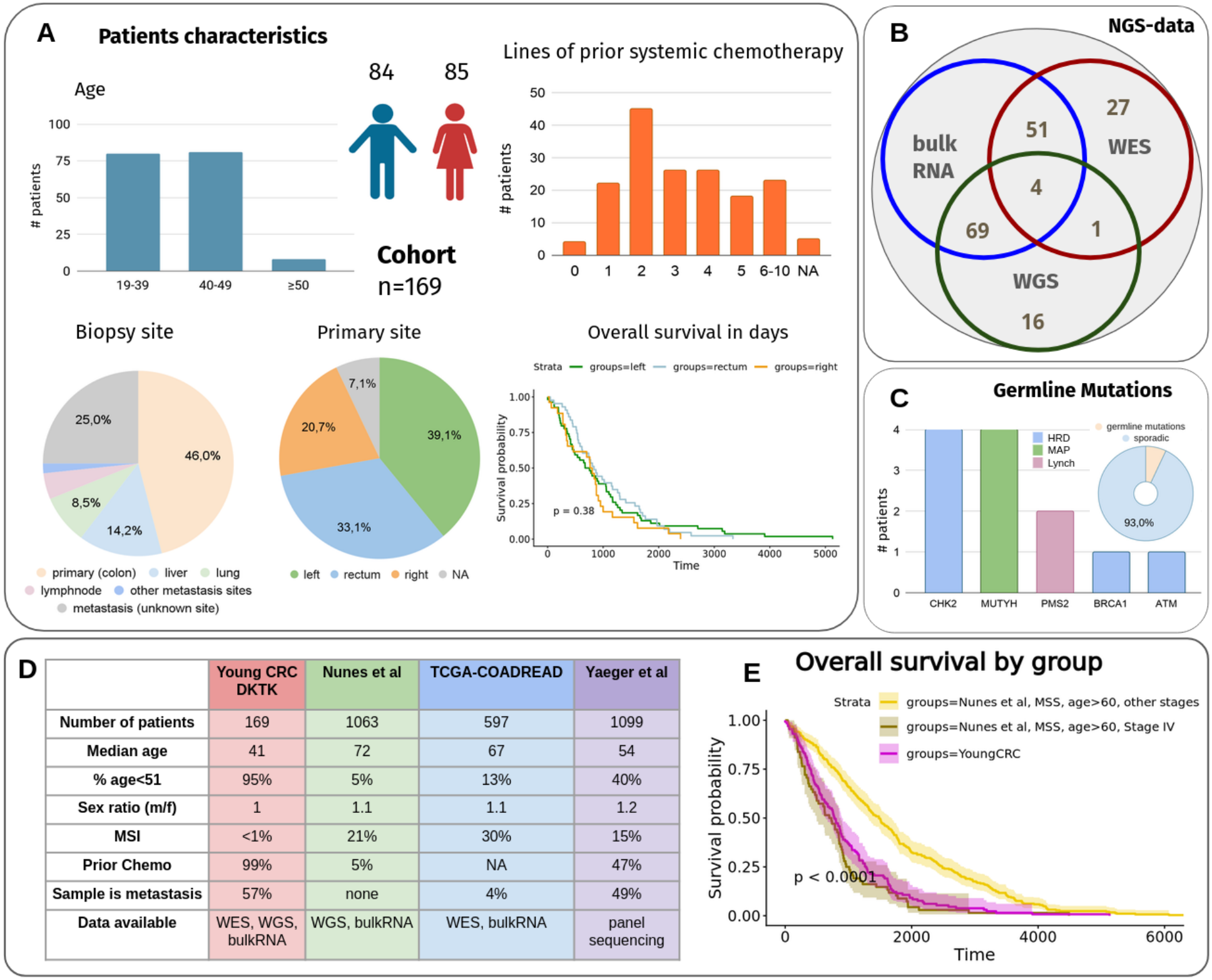
Young CRC clinical characteristics and molecular data. **A:** Overview of clinical characteristics including age at diagnosis, sex, lines of systemic chemotherapy administered prior to sequencing, biopsy site, primary site and overall survival stratified by primary site. **B:** Venn diagram showing number of samples for each data modality. **C**: Summary of hereditary predisposition. **D**: Summary of clinical and molecular data of all cohorts analysed. **E:** Kaplan – Meier plot of overall survival in Nunes et al and YoungCRC cohort. Nunes et al cohort is filtered for MSS status and age >60 and stratified by stage (Stage IV vs other stages).

### SNV, CNV and SV calling

Somatic single-nucleotide variants (SNVs) and indels were called using Mutect2 ^31^, and germline variants using GATK HaplotypeCaller, followed by VEP annotation and somatic variant filtering. Germline analyses were restricted to pathogenic or likely pathogenic variants. Copy-number alterations and tumor purity/ploidy were estimated using ASCAT, with Battenberg ^32^ additionally applied to WGS data. Structural variants (SVs) were identified using BRASS, following previously described procedures ^29^.

### TMB calculation and mutational landscape

The tumor mutational burden was calculated both on WES and WGS data with the exclusion of panel sequencing data ^30^. TMB estimates for TCGA were extracted from the maftools^33^ R package using tcgaCompare() function. Variants counted in had to have at least 5% VAF, 10 x normal and 20x tumor coverage. Mutations were counted and plotted with the maftools^33^ package.

### Mutational and CIN signatures

Mutational signatures were extracted de novo from WES and WGS using SigProfilerExtractor ^34^. COSMIC v3.4 SNV and indel signatures were fitted to WGS data using MutationalPatterns ^35^ and SigProfiler. Chromosomal instability (CIN) signatures were quantified using CINSignatureQuantification ^36^.

### HRD, MSI and WGD

MSI status was computed with msisensor-pro ^37^. Msisensor-pro was run on bams from WES and WGS data. Samples with a score above 20% were labeled as MSI. HRD score was computed with scarHRD ^38^ on previously called CNVs and ploidy estimates from WGS and WES data. Whole-genome duplication (WGD) was inferred following Gerstung et al ^39^.

### Mutation timing analysis

Mutation timing was inferred using MutationTimeR^39^ from WGS-derived SNVs, CNVs, purity/ploidy estimates, and subclonal distributions inferred with sciClone. Analyses were restricted to microsatellite-stable (MSS), non-hypermutated tumors (Nunes et al cohort: n=680).

### Transcriptome analysis

Count matrices from three cohorts were variance-stabilized and batch-corrected using limma preserving effects associated with age at diagnosis and sex. Principal-component analysis was performed before and after batch correction.

Consensus molecular subtypes were assigned using CMScaller ^40^. Published immune and CRC-associated transcriptional signatures were scored using GSVA.

### Integration and statistical testing of clinical and molecular data

Categorical variables were compared using Fisher’s exact test, and continuous variables using Wilcoxon tests or type II analysis of variance (ANOVA), as appropriate. Outcomes were log-transformed where necessary to approximate normal distribution and ANOVA models included cohort and other relevant covariates. In cases where outcomes were proportions (range 0-1) beta regression or fractional logistic regression was used. Comparisons required >20 samples per group, with the exception of mutation timing analysis. Survival analyses were performed in R, with visualization using survminer. P values were adjusted using Holm or Benjamini–Hochberg methods where applicable.

Detailed information are available in suppl. Methods.

## Results

### Clinical characteristics of Young CRC and LO-CRC

169 patients with advanced/metastatic colorectal cancer were identified from the NCT/DKTK MASTER program (“YoungCRC”, Figure 1A). Throughout this manuscript, we refer to our cohort as “YoungCRC” to distinguish it from the predominantly late-onset comparator cohorts, which also included a small proportion of younger patients, and to acknowledge that our clinically selected cohort may not fully represent the broader EO-CRC population.

The median age at diagnosis of the YoungCRC cohort analyzed in this study was 41 years (Figure 1A,D), and only 8 patients were older than 50 years (7 between 50 and 55). The sex ratio was approximately equal between males and females. Most tumors originated in the left colon or the rectum (Fig 1A), whereas only 21% originated from the right colon. The median overall survival after diagnosis was 2.2 years. All but four patients with available treatment data had received one or more lines of systemic chemotherapy before sequencing (Figure 1A). The most common prior systemic treatment regimens were FOLFOX- or FOLFIRI-based chemotherapy, often combined with bevacizumab, panitumumab, cetuximab, or aflibercept. Sequenced tissue was derived from the primary tumor site in 46% of patients and from metastatic sites in 54%. The liver was the most common metastatic site, followed by the lung (Fig 1A). Molecular characterization was done on multiple levels (Fig 1B). All tumors, except one sample were microsatellite-stable (MSS); the single microsatellite-unstable tumor had a MSIsensor score of 0.22. Genetic testing identified germline mutations in the homologous recombination (HR) pathway in two patients (*CHK2, ATM*). Analysis of germline variants from matched normal samples confirmed these findings and identified four additional cases with HRD mutations, two patients with pathogenic or likely pathogenic mutations in the *PMS2* gene (Lynch syndrome) and four patients with pathogenic or likely pathogenic mutations in the *MUTYH* gene (MAP syndrome). Taken together, these findings suggest that the cohort largely comprises sporadic CRC with a germline predisposition of 7% (Figure 1C).

For comparison, we used publicly available data from three different colorectal cancer cohorts: 1) TCGA-COAD and TCGA-READ (referred to as TCGA) 2) Nunes et al, a large Swedish WGS cohort published in 2024 ^29^ and 3) Yaeger et al ^30^, a metastatic targeted gene panel sequencing cohort (Fig 1D, S1A-C). Both TCGA and Nunes et al cohort differed substantially in clinical characteristics from the YoungCRC cohort, while the Yaeger et al. cohort had a similar composition (Fig 1D). Unless otherwise specified, the late-onset colorectal cancer (LO-CRC) cohorts were filtered for age (age >60) and MSS status (to exclude genetic predisposition syndromes) (Fig S2E). To account for differences in available molecular data types, clinical annotations, and cohort composition, different subsets of the LO-CRC comparison cohorts were used throughout this study. (Fig S1B,C, S2E) with numeric labels indicating the sample selection criteria, while letter labels indicating the cohort source.

The median age at diagnosis was 72 years in the Nunes et al. cohort, 67 years in TCGA, and 54 years in Yaeger et al. cohort (Fig 1D, Fig S2A-C). Median overall survival in the Nunes et al cohort was 6.4 years. However, in MSS, stage IV (comparison 3b) tumors median OS was of 2.3 years and did not significantly differ from the OS in the YoungCRC cohort (Fig 1E).

### The molecular profile of MSS EO-CRC resembles that of MSS LO-CRC

The most common molecular alterations in the YoungCRC cohort included TP53 (78%), APC (70%), and KRAS (47%) mutations (Fig 2A). In the LO-CRC cohorts (n=983), APC was the most frequently mutated gene. TP53 was enriched in YoungCRC cohort without consistent statistical significance (comparison 4abc, n_Nunes=563, n_TCGA=265, n_Yaeg=155, Fig2B). Within the Yaeger et al. cohort, TP53 mutations were significantly enriched in younger patients (age <50, n=293) compared to older (age >60, n=155) (fdr = 0.006, Fig S3A). A difference between age group was also observed in the other LO-CRC cohorts, however with no significance. A higher prevalence of TP53 mutations in EO-CRC seems to be a consistent finding across all comparisons: a well-known phenomenon which was confirmed by recent meta-analyses ^5,17^. Among other CRC-associated genes, only *TCF7L2* was more abundant in YoungCRC, however, with no statistical significance.

**Figure 2.**
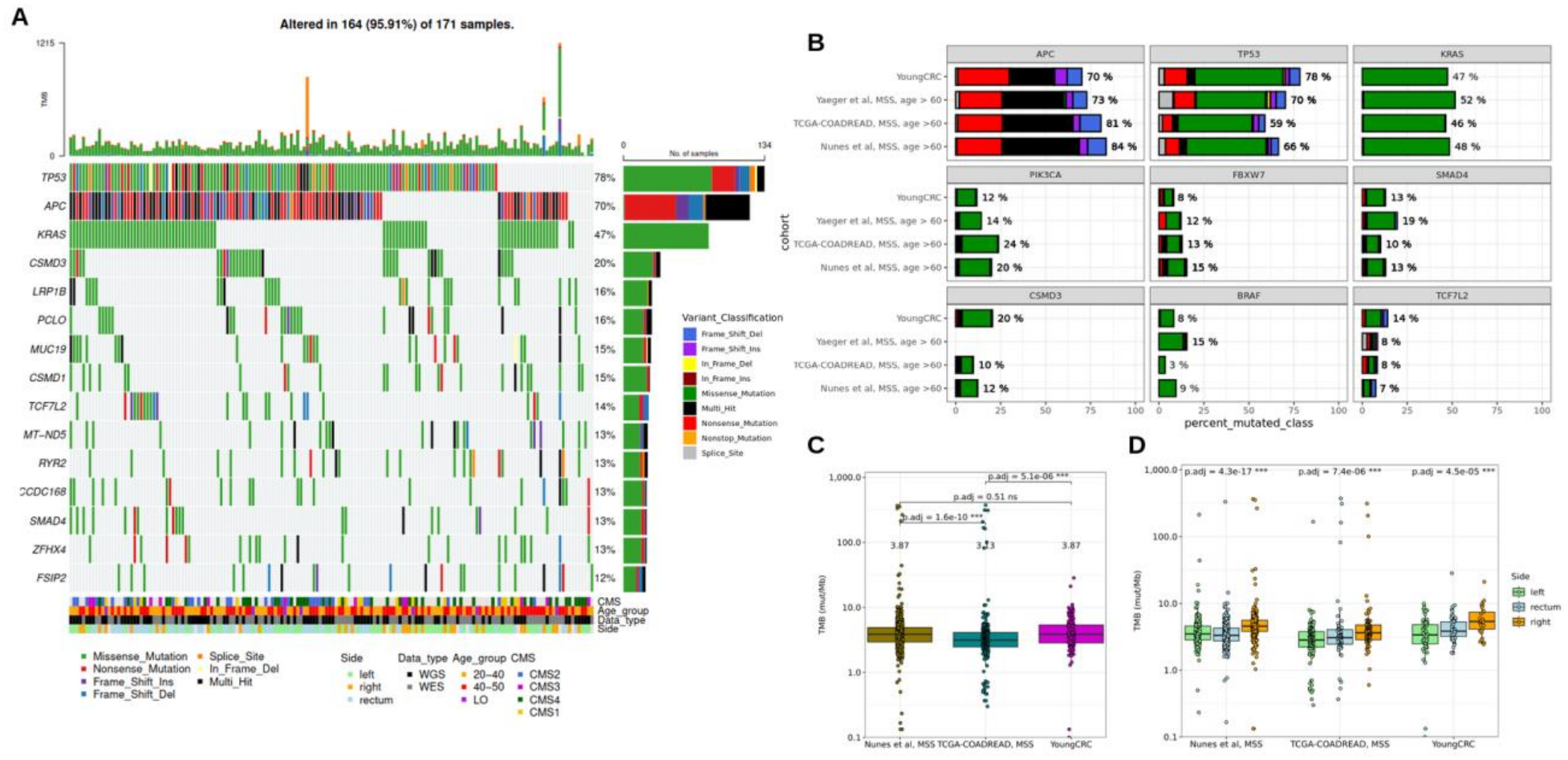
Genomic landscape: SNV and TMB. **A:** Oncoprint of the top 20 most common SNVs in the YoungCRC cohort. Samples are annotated by tumor side, data type (WGS/WES), age group, and CMS classification. **B:** Abundances in selected CRC driver genes by cohort. In Nunes et al, TCGA-COADREAD and Yaeger et al cohort only MSS samples from patients above the age >60 were selected (LO-CRC). **C:** Boxplot of TMB for Nunes et al (MSS), TCGA-COADREAD (MSS) and YoungCRC. **D:** Similar as in C but stratified by tumor side.

The tumor location is known to influence the mutational landscape of CRC ^41^, with BRAF, KRAS and PIK3CA mutations being common to right-sided CRC (in all cohorts, fdr<0.1, Fig S3B). In addition, *TCF7L2* and *APC* mutations were significantly enriched in rectal carcinoma of YoungCRC patients (Fig S3B), which was not observed in other LO-CRC cohorts (comparison 2c, Fig S3B).

The median tumor mutational burden (TMB) was 3.87 mutations/megabase (Mut/Mb) and was comparable to TCGA-COADREAD (3.5 Mut/Mb overall, 3.1 Mut/Mb for MSS samples, comparisons 1a, 2a Fig 2C) and Nunes et al. cohort (4.3 Mut/Mb overall, 3.87 Mut/Mb for MSS samples, Fig. 2C, comparisons 1b, 2b). In all 3 cohorts, tumor sidedness was associated with TMB (*p= 2.5e-10***, ANOVA Type II,* Fig 2D), which was higher in the right colon.

Frequencies of the major single-nucleotide substitution classes were highly similar between all three late-onset CRC cohorts, confirming their overall similarity (Fig S3C).

In contrast, the YoungCRC cohort revealed remarkable differences to the LO-CRC cohorts, such as a lower proportion of C>T substitutions and a higher proportion of T > X substitutions and transversions (Fig S3C, comparison 4abc).

### EO-CRC transcriptome shows an increase in inflammation in comparison to LO-CRC

PCA analysis of bulk transcriptome data was performed for the YoungCRC cohort as well as the batch corrected and combined data set of the YoungCRC (n=124), TCGA-COADREAD (n_pat=581, n_samples=615) and Nunes et al cohort (n=1063) (comparison 1ab). Batch correction was used to remove unwanted variance (cohort, sex) and retain biological variance of interest (MSS, side, stage, age). Both analyses revealed that most of the data variance could be explained by CMS and MSI status. Also after excluding MSI samples most variance was explained by CMS (Fig 3A-B, S4A-F).

**Figure 3.**
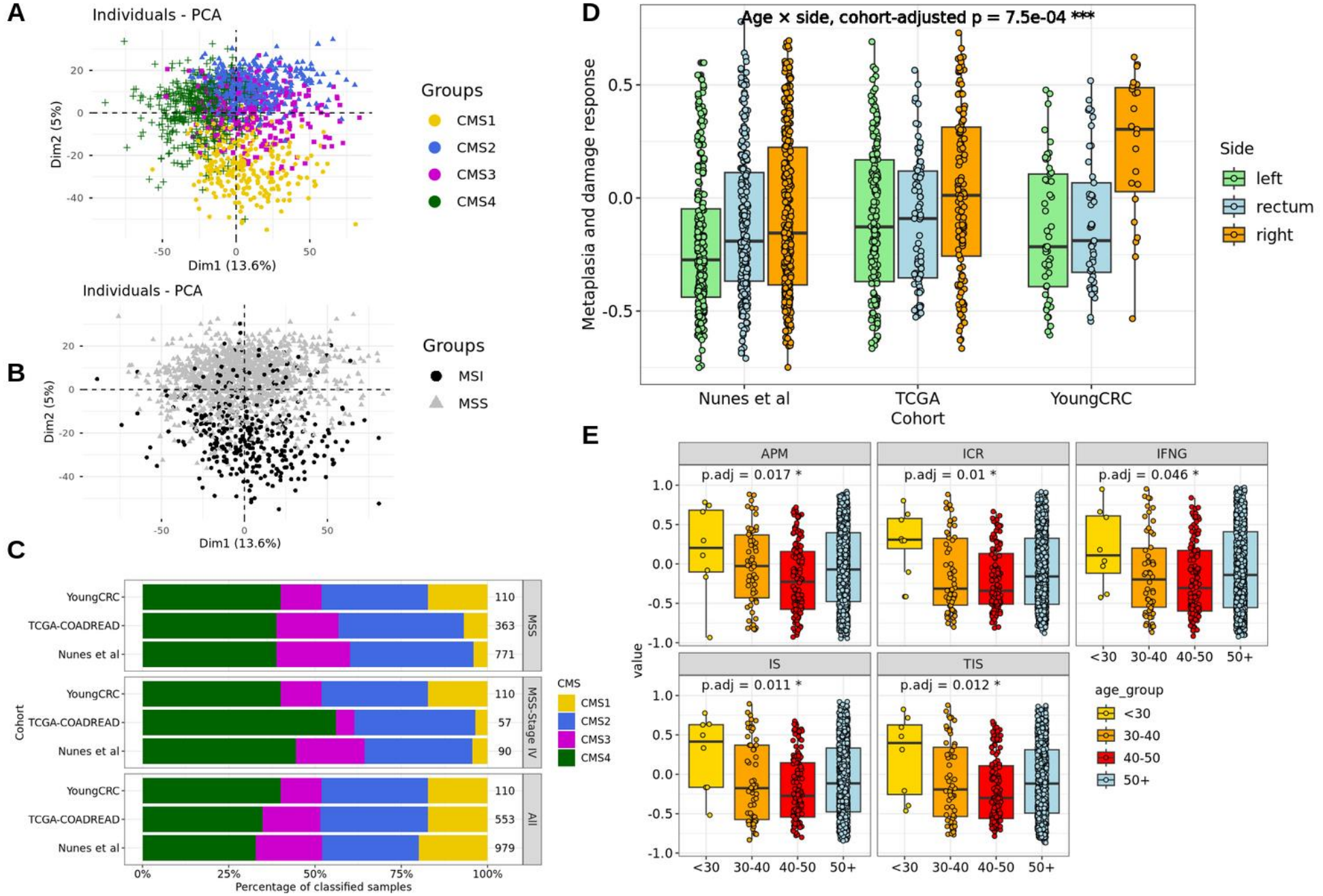
Bulk-transcriptome landscape of EO-CRC vs LO-CRC. **A:** PCA plot of integrated, batch corrected bulk transcriptome from Nunes et al (all samples), TCGA-COADREAD (all samples) and YoungCRC cohorts. Samples are colored by CMS classification. **B:** Same as in A but colored by MSI status. **C:** Stacked barplots of CMS frequencies in MSS (upper), MSS – Stage IV (middle) and all samples from 3 cohorts. D: GSVA-based score of Metaplasia and Damage response signature stratified by cohort and side (MSS only). **E**: Boxplots showing same scores as in C, stratified by age group (MSS only).

CMS classification was performed on all 3 mentioned cohorts. In MSS tumors, YoungCRC had more CMS1 and less CMS3 than LO-CRC (Fig 3C S4G-I). CMS4 was generally related to the tumor stage and more abundant in stage IV tumors across both LO-CRC cohorts (Fig 3C). In all cohorts CMS1 and CMS3 were more abundant in the right colon and CMS2 in the left and rectum (Fig S4J)

Cell cycle program was lower expressed, while fatty acids program was higher expressed in CMS1 of YoungCRC (Fig S4G-I). Overall patterns of expression in CMS-specific programs were highly similar in TCGA and Nunes et al, irrespective of MSS status, while YoungCRC showed some differences especially in CMS1 and CMS3 (Fig S4G-I).

Pathway activity, measured by progeny scores were all associated with CMS and in addition nine progeny scores were associated with MSS status, nine with tumor stage and eleven with side (Anova type II, adjusted for cohort, p.adj<0.01). No pathways were associated with age after removing effects of cohort, MSI status and stage.

Transcriptional signature for inflammatory bowel disease ^42^ did not show significant association with age, but rather with MSI status, side and stage. Analysis of 23 CRC transcriptional signatures in MSS tumors revealed that metaplasia-associated programs were significantly influenced by age and tumor sidedness, with the strongest enrichment in younger patients with right-sided tumors (age:side, p= 0.0007 *** and p=0.002 ***, Fig3D, S5A). Other signatures showed no consistent age association.

Five inflammation scores tested were negatively associated with stage IV and positively associated with MSI status and CMS1/CMS4 across all cohorts (Fig S5B-D). Inflammation was higher in YoungCRC cohort when filtering for MSS and Stage IV (Fig S5C). The highest inflammation was observed in patients below 30 years of age (Fig 3E). Samples labeled as high TMB had higher APM score (fdr<0.05, Fig S5F). Inflammation was marginally associated with the absence of single-base substitution signature SBS93 (Fig S5G). ^42^

### Distinct mutational processes shape YoungCRC beyond age-associated mutagenesis

To identify additional aspects of mutational signatures, only WGS data from MSS, non-hypermutated samples were used to ensure comparable and reliable results between EO-CRC and LO-CRC (comparisons: 6b,7b, Fig S1B).

The most prevalent SBS signatures in both LO-CRC (n=561) and YoungCRC (n=89) were SBS1 and SBS18 present in more than 80% of samples (Fig 4A-B, S6A). In addition, signatures for chemotherapy (SBS35), for MMR deficiency (SBS6), and with unknown etiology (SBS8, SBS17a, SBS17b and SBS93) were more prevalent in the YoungCRC cohort (Suppl Table 1, Fig 4C, comparison 6b). SBS93 was enriched in the <50 age group (OR Nunes et al age <50, 2.1, pval=5e-3**) across both cohorts.

**Figure 4.**
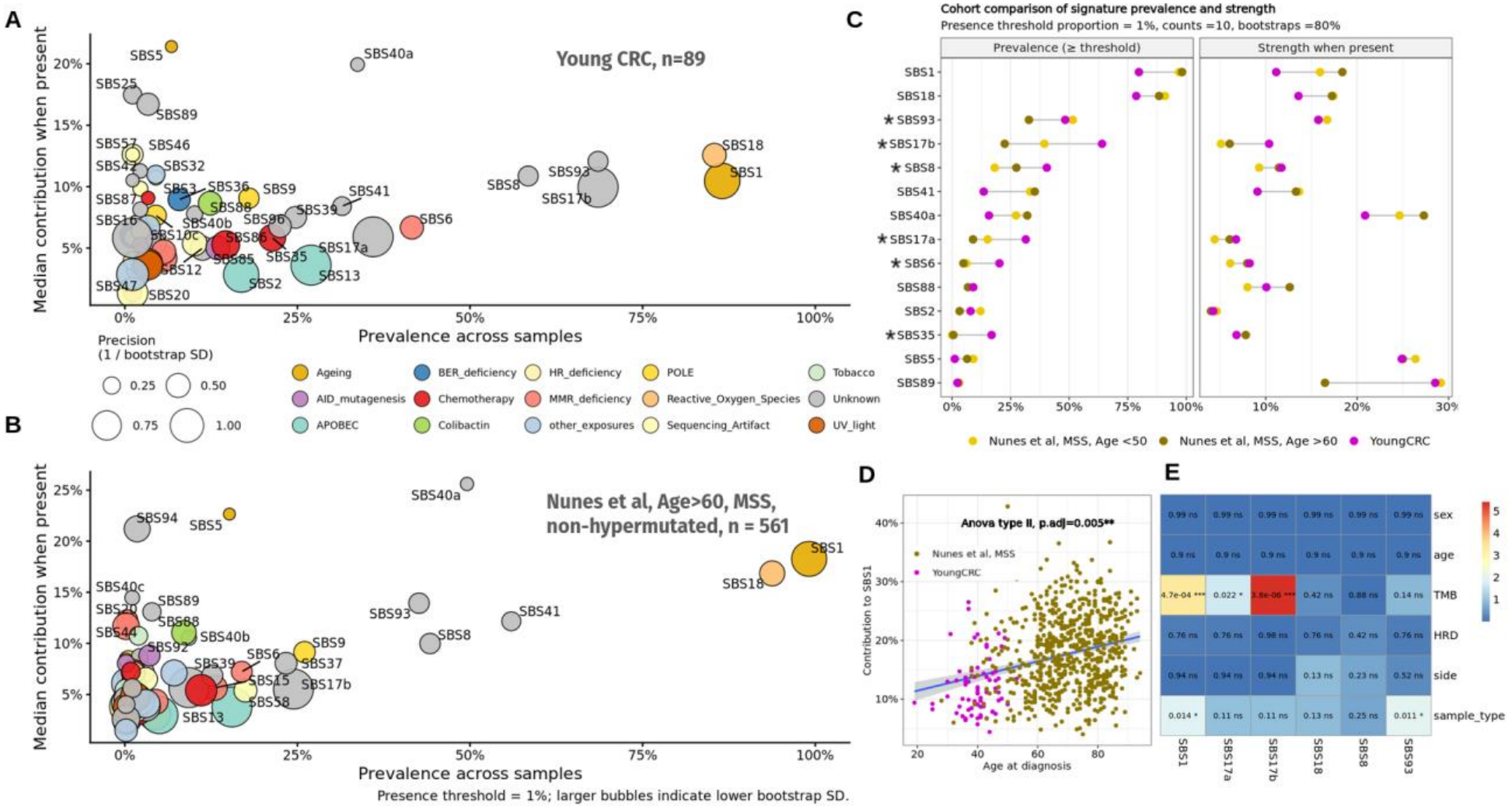
Mutational signature in EO-CRC vs LO-CRC. **A:** Dotplot of prevalence across samples vs median contribution per sample of cosmic SBS signatures in YoungCRC cohort (WGS only). Dot sizes are inversely proportional to the median bootstrap SD (the larger the dot, the more robust). Dots are colored by known etiologies (adapted from the cosmic website). **B**: Similar as in A, but for Nunes et al cohort (MSS, non-hypermutated, age>60). **C:** Dotplots comparing the prevalence and median contribution (here strenght) of selected SBS signatures across cohorts and age groups (Nunes et al, MSS, non -hypertmutated age>60 and age <50). **D:** Correlation plot of SBS1 contribution vs age at diagnosis in both cohorts (MSS, non-hypermutated). **E:** Heatmap of negative log10 adjusted p-values of Anova type II between clinical variables and signature contribution for the YoungCRC cohort.

We tested for associations between clinical covariates and SBS contribution while adjusting for cohort (Table 2). SBS1 was the only signature significantly associated with age after adjusting for cohort (Fig 3D, S6B,C, Table 2). Although the ageing-associated SBS1 signature was the most prevalent signatures in both cohorts, SBS1 was more prevalent and contributed a greater proportion of mutations in LO-CRC than in EO-CRC, suggesting that other mutational processes contribute more substantially to the mutational burden in EO-CRC.

Additional correlation analyses show a mixed picture. SBS1 showed a negative, while SBS17b showed a positive association with TMB (Fig 4E, S6B-C, Suppl Table 2). In the YoungCRC cohort SBS93 relative contribution was higher in metastatic samples compared to primary samples (Fig 4E, S6E), while SBS8 showed a higher tendency in HRD-positive samples (Fig S6F). Presence of SBS8 and/or SBS93 was associated with better OS in YoungCRC (Fig S7A,B, log-rank, SBS8 : p =0.01**, SBS93 : p=0.04*). Given that most YoungCRC samples were derived from patients with prior treatment exposure and advanced-stage disease, we investigated whether the enrichment of SBS8 and SBS17b could be attributed to treatment history or tumor stage. Neither SBS8 nor SBS17b were enriched_in pre-treated (n=101) or stage IV (n=87) samples in the Nunes et al cohort. However, longitudinal analysis of paired biopsies collected from one patient before and after 5-fluorouracil (5-FU) treatment revealed increased relative contributions of both SBS17 and SBS8 in the post-treatment sample (Figure S7C).

SBS88, which is related to colibactin and was previously described to be associated to EO-CRC ^20^ was present in only ∼10% of the YoungCRC samples. SBS88 showed no significant enrichment in the age<50 group (Fig 4C, Fig S6C).

Additional results on mutation-level probabilities of individual SBS signatures can be seen in Supplementary results.

The most prevalent indel signatures in both cohorts were associated with MMR deficiency (ID1 and ID2) or unknown (ID14, Fig S8A-B). The contribution to ID1 was positively associated with age (Fig S8C, Anova type II, padj=0.003**) and ID2 showed significantly lower contribution in YoungCRC (Anova type II, padj=1.4e-20**). The colibactin-associated signature ID18, was present in 5-10% of samples in all cohorts and age groups with a higher contribution in the Youn CRC cohort (median: 35% of the mutations, Fig S8A). All YoungCRC samples with ID18 also had SBS88.

### CNV analysis reveals higher chromosomal instability in EO-CRC

CN alterations, purity, and ploidy were compared only to Nunes et al cohort, as the data for TCGA-COADREAD was incomplete (see Fig S1A,B, comparisons 2b and 4b). Overall, CNV profiles between EO-CRC (all: n=169, non-WGD: n=48) and LO-CRC (all: n=696, non-WGD: n=424) showed similar patterns (Fig 5A, S9A,B). Canonical alterations such as loss of chr8p, chr17p and chr18 were common in both groups (Fig 5A). Overall, the YoungCRC cohort showed a higher prevalence of gains (Fig S9A,B). The most frequently deleted gene in both cohorts was *RBFOX1,* affecting 13% of LO patients and 15% of EO patients. FHIT and SMAD4 were among the most commonly deleted tumor suppressor genes. In the YoungCRC cohort, KRAS, CDX2, and FLT1/3 showed high-level amplification (copy number > 10).

**Figure 5.**
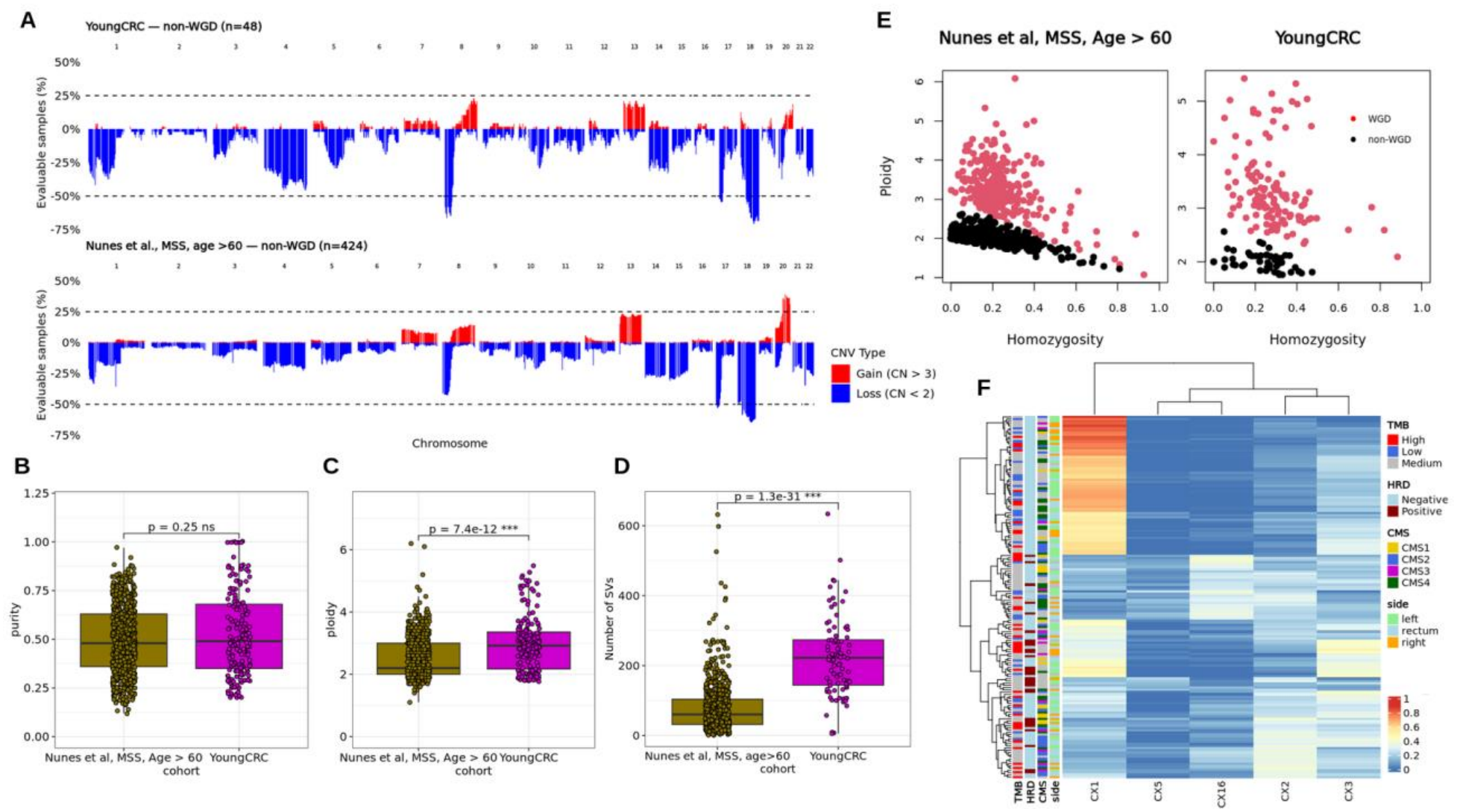
Chromosomal instability patterns in EO-CRC vs LO-CRC. **A:** CNV frequency plot. Red bars represent percentage of samples with gains (cn >3) in the specific chromosomal region (bin). Blue bars represent percentage of samples with losses (cn <2) in the specific chromosomal region (bin). Only non-WGD samples are plotted. Neutral samples are included. Upper panel: YoungCRC, Lower panel: Nunes et al, MSS, age>60. **B**: Estimated tumor purity (ascat/battenberg) in YoungCRC vs LO-CRC (Nunes et al, MSS, age >60). **C:** Estimated tumor ploidy (ascat/battenberg) in YoungCRC vs LO-CRC (Nunes et al, MSS, age >60). **D:** Number of SV (estimated by BRASS) in YoungCRC vs LO-CRC (Nunes et al, MSS, age >60). **E:** Scatterplot of estimated homozygosity vs estimated ploidy. Dots are colored by WGD status. **F:** Heatmap of CIN signature contributions in YoungCRC cohort. Samples are annotated by side, TMB, HRD, and CMS.

Structural variants analysis showed a significantly higher number of SV events in the YoungCRC cohort, with more than 200 SV events per sample on average (p-value = 2.2e-16***, Fig5D, comparison 4b). In particular, the most prevalent SV in YoungCRC were translocations (Fig S8E), whereas deletions predominated in LO-CRC.

The estimated tumor purity between Nunes et al cohort and the YoungCRC cohort was almost identical (comparison 4b, p-val ns, Fig 5B) with a median of around 0.5.

We computed the genomic instability scores (Fig S9C) showing a higher percentage in the YoungCRC cohort with 18%, whereas in the MSS, stage IV samples of the Nunes et al cohort it was around 8% (comparison 3b). The high HRD score was mainly driven by telomeric allelic imbalance (TAI) and large scale translocations (LST) (Fig S9C). Although, somatic variants in HRD genes (*ATM, BRCA1/2, PALB2*) affected 11% of YoungCRC patients, the overlap between these patients and HRD-positive patients by HRD-score was very low (n=2).

The distributions of CIN signatures ^43^ extracted from CNV calls were overall similar between LO and EO (Fig 5F, S9D). Signatures related to impaired HR were positively associated with HRD status (Fig 5F). CX1 was the most common signature in both cohorts. CX2, CX3 and CX5 signatures were enriched in YoungCRC (p<0.0001***, Fig S9D, comparison 4b); these signatures are all known to be associated with impaired HR. CX1 and CX16 were enriched in LO-CRC (Fig S9D).

In addition, ploidy was significantly higher in the YoungCRC cohort (comparison 4b, p-val 7.4e-12***, median ploidy EO=2.9, median ploidy LO=2.1, Fig 5C,E). The percentage of WGD (whole genome duplication) was higher in the YoungCRC cohort (72%) than in LO-CRC in all comparisons (32% in all samples, 38% in MSS, age >60, and 43% MSS, age >60, stage IV, comparison 1b, 4b and 3b, Fig 5E).

In both cohorts, TP53 mutations were substantially enriched in WGD-positive tumors, increasing from 53% to 86% in the LO-CRC (comparison 2b) and from 64% to 84% in the YoungCRC cohort. Interestingly, APC mutations were consistently more frequent in the LO-CRC cohort, irrespective of WGD status. These findings suggest that the higher prevalence of WGD-positive tumors in YoungCRC may partly account for the overall enrichment of TP53 mutations in this cohort. Conversely, given the established role of TP53 dysfunction in facilitating tolerance of genome doubling, the increased frequency of TP53 mutations may itself contribute to the higher prevalence of WGD in YoungCRC.

Collectively, these observations indicate a higher degree of chromosomal instability in MSS EO-CRC compared to MSS LO-CRC.

### TP53 alterations are early and of clonal nature in EO-CRC

Given the distinct nature of mutational processes and increased chromosomal instability, we investigated the clonality and timing of molecular alterations to better understand how these arise and accumulate during tumor evolution in EO-CRC.

Somatic SNVs were classified as clonal or subclonal, with clonal mutations further categorized as early clonal, late clonal, or clonal NA. Within the YoungCRC cohort (n=89), the relative proportions of clonal and subclonal mutations varied considerably across individual tumors (Fig. S10A). Regression analysis revealed a significant association between subclonal proportion and HRD status (FDR-adjusted P = 0.001), while the association with age did not reach statistical significance (FDR-adjusted P = 0.06; Fig. S10A) in Young-CRC.

In the Nunes et al. cohort (MSS, non-hypermutated, n=561 comparison 8b), subclonal proportions showed no pronounced differences across tumor stages, although a tendency to lower subclonal proportions was observed with increasing stage (betareg, fdr= 0.03*, Fig. S10B).

Similar as in YoungCRC, subclonal proportions were also marginally associated with age (Fig S10C, betareg, FDR-adjusted P=0.03* and S10D-E).

Despite these cohort-level patterns, substantial intertumoral heterogeneity in mutation clonality was observed across the examined groups. Analysis of single CRC drivers revealed that *TP53* mutations showed a higher proportion of clonal events in YoungCRC, which was retained also after filtering for Stage IV samples (Fig 6A, S10F, p=0.002, OR 2.41, comparison 6b, 7b). This finding was confirmed within the Nunes et al. cohort (comparison 6b vs 7b), where patients younger than 50 years had a higher proportion of clonal *TP53* mutations similar to the YoungCRC cohort (Fig 6A, p=0.06, OR 2.35).

**Figure 6.**
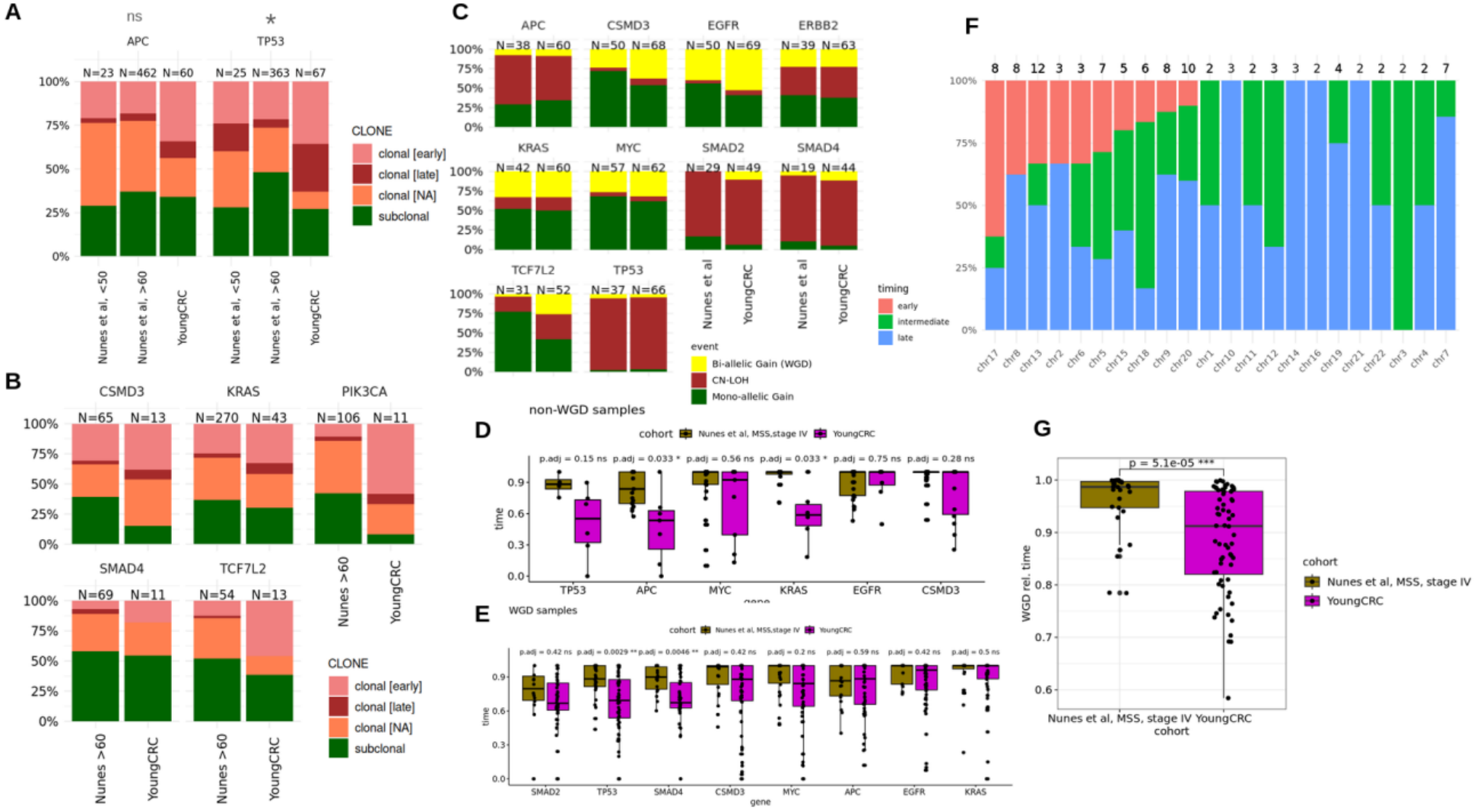
Mutation timing analysis in EO-CRC vs LO-CRC. **A:** Stacked barplots showing proportions of clonal-early, -late, -NA and subclonal SNVs affecting TP53 and APC in Nunes et al cohort (MSS, non-hypermutated, age>60 and age <50) vs YoungCRC. The number on top of the bar indicates the number of patients with a mutation in the respective gene. **B:** Similar as in A but for other CRC driver genes and restricted to Nunes et al, MSS, non-hypermutated, age >60. **C:** Stacked barplots showing proportions for CNV types in selected CRC driver genes in YoungCRC vs Nunes et al, MSS, hypermutated, stage IV. The number on top of the bar indicates the number of patients. **D:** Boxplots showing relative timing of CNV events affecting selected CRC -driver genes for all WGD-negative-samples of the YoungCRC cohort vs WGD-negative, MSS, non-hypermutated, stage IV samples from the Nunes et al cohort. **E:** Same as in D but for WGD samples. **F:** Stacked barplot showing proportions of early (est. timing < 0.5), intermediate (est. timing 0.5-0.75) and late (est. timing >0.75) CNV events affecting at least 25% of the respective chromosome. Only WGD-negative samples from YoungCRC cohort are shown (n=17). The number on top of the bar indicates the number of patients. **G:** Relative timing of WGD in YoungCRC vs MSS, non-hypermutated, stage IV Nunes et al.

The clonal events of TP53 can be categorized as late-clonal, whereas driver mutations of *APC* were more often early clonal in YoungCRC compared to LO-CRC (APC: OR 2.2, pval=0.007, TP53: OR:5.5, pval=7.8e-6***). Overall, driver gene mutations were mostly clonal, with the exception of *SMAD4* which showed a higher proportion of subclonal mutations (Fig 6B).

Copy-number events tended to have lower relative timing values in the YoungCRC cohort, with chr17 being the only chromosome with significantly lower timing among non-WGD samples (Fig S10E, comparison 6b). Across both cohorts, the copy-number landscape of key CRC drivers was broadly consistent with known disease biology: APC, TP53, SMAD2, SMAD3 and SMAD4 were predominantly affected by loss-of-heterozygosity events, whereas MYC, BRAF, EGFR and CSMD3 were almost exclusively affected by copy-number gains (Fig 6C, comparison 3b).

Among CNV events in selected driver genes, those affecting SMAD2, SMAD4, TP53 and APC were the earliest (Fig 6D,E). APC and TP53 timing were similar within the YoungCRC cohort, although differences were difficult to establish due to low sample size (n=6, non-WGD). MYC, CSMD3 and EGFR gains were late-occuring events in both cohorts. In non-WGD samples CNVs affecting TP53, APC and KRAS occurred earlier (padj =0.1 and padj =0.03) in YoungCRC (Fig 6D). When looking at WGD samples, there was a significant difference in timing between cohorts for TP53, but not for APC nor KRAS (Fig 6E, comparison 3b). Despite low sample sizes we could see a consistently lower relative time in CNVs affecting chr17 and TP53.

In the YoungCRC cohort (n=17) we could stratify chromosome events (involving at least 25% of the chromosome length) into early (time<0.5), intermediate (time 0.5-0.75) and late (time>0.75) according to the original publication ^39^. Chr 17 had the highest proportion of early events, followed by chr 8 and chr13 (Fig 6F).

In both cohorts, WGD occurred rather late in tumor evolution, although timing was significantly earlier in YoungCRC. (Fig 6G, median relative time in Young-CRC 0.85 and in Nunes et al, MSS, Stage IV 0.94, comparison 3b). These results, together with the earlier relative timing of chr17 loss and the increased prevalence of WGD, higher ploidy, and elevated HRD/CIN-related scores support a model in which TP53-associated chromosomal instability is a more prominent evolutionary feature in the YoungCRC cohort.^43^

## Discussion

In this multilayer characterization of early-onset colorectal cancer (EO-CRC) from the German MASTER program, EO-CRC and later-onset CRC (LO-CRC) were broadly similar across genomic and transcriptomic layers. However, EO-CRC showed greater chromosomal instability (CIN), including higher ploidy, more frequent whole-genome doubling (WGD), increased copy-number gains and structural-variant burden, and more prominent homologous recombination deficiency (HRD)-like scarring. Greater TP53 mutation clonality and inferred early chromosome 17 loss are consistent with early TP53 disruption during the evolution of a CIN-enriched subset of EO-CRC, although a causal relationship cannot be established.

MASTER preferentially enrolls patients with advanced, rare, or difficult-to-treat cancers and requires fresh tumor tissue. Accordingly, our cohort was predominantly advanced-stage, microsatellite-stable (MSS), and left-sided or rectal, consistent with reported EO-CRC patterns ^1,2,19^. Pathogenic germline variants occurred in fewer than 10% of patients, less frequent than in population-based series ^9,10,18^. This proportion may partly reflect cohort selection, including the predominance of advanced-stage MSS tumors, but differences in ascertainment and germline variant assessment should also be considered. Consequently, the prevalence of hereditary predisposition in this selected cohort cannot be extrapolated to the general EO-CRC population.

EO-CRC showed frequent TP53 and infrequent BRAF alterations, consistent with its distal predominance and previous studies ^17–19,41^. Nevertheless, TP53 enrichment persisted in most age- and location-stratified comparisons, suggesting that tumor sidedness does not fully explain this association.

Tumor mutational burden was comparable across age groups, whereas copy-number and structural features more clearly differentiated EO-CRC from LO-CRC. Higher ploidy, WGD frequency, and HRD-associated scores accord with reports of TP53 loss and WGD in non-hypermutated EO-CRC ^44^. Our findings also overlap with the genome-doubled MSS subgroups described by Cornish et al ^26^ : MSS-WGD-A, associated with SBS93 and earlier presentation, and MSS-WGD-B, associated with distal location and colibactin signatures. However, age, stage, metastatic sampling, and treatment exposure remain difficult to disentangle; these patterns may characterize a selected CIN-rich subset rather than EO-CRC generally.

HRD-like genomic scars were not consistently accompanied by pathogenic alterations in canonical homologous-recombination genes and should not be equated with classical BRCA-like deficiency. These scores may reflect broader CIN, replication stress, WGD-associated allelic imbalance, or non-canonical repair defects.

Among MSS, non-hypermutated tumors, mutational-signature profiles were broadly similar across age groups. SBS93 was more frequent in younger patients, consistent with recent whole-genome analyses ^29^. Colibactin-associated SBS88 and ID18 had similar prevalence, although ID18 burden was higher in EO-CRC, supporting a possible contribution of microbial exposure in some tumors rather than an EO-CRC-specific process ^20^. Given the previously reported association between SBS17b and 5-FU exposure ^43^, these findings suggest that prior chemotherapy may contribute, at least in part, to the elevated SBS17b activity observed in YoungCRC tumors. In contrast, the biological processes underlying SBS8 remain less well defined, although previous studies have implicated defects in DNA repairs mechanisms ^44^. Notably, the longitudinally sampled tumor underwent whole-genome doubling (WGD) between the two biopsies, suggesting that the increased SBS8 contribution might reflect changes genomic instability.

Transcriptomic profiles and consensus molecular subtype (CMS) distributions were largely comparable across age groups. Expression variance was driven predominantly by biological factors, particularly CMS and MSI status. The modest CMS1 increase and CMS3 decrease among MSS-like EO-CRC tumors could reflect immune infiltration, but CMS assignment also depends on tumor location, stage, and cellular composition ^45^.

Immune and inflammatory scores were higher in EO-CRC, particularly among patients younger than 30 years. Although most pronounced in CMS1 and MSI-like tumors, these signals also occurred in MSS subsets. They may reflect age-related host immunity, tumor-intrinsic differences, or microenvironmental composition. Within CMS groups, EO-CRC exhibited lower cell-cycle scores in CMS1 and higher in CMS3 and CMS2, whereas CMS4 was similar across age groups. Without single-cell data, these differences cannot be assigned to malignant, immune, or stromal compartments but suggest heterogeneity within established CMS classes.

Metaplasia-like gene expression programs ^45,46^ were increased in EO-CRC, with the most pronounced enrichment observed in right-sided MSS EO-CRC. Interestingly, this coincided with a higher frequency of TP53 alterations, raising the possibility of persistent epithelial regenerative plasticity, as experimental evidence suggests that p53 loss can impair the resolution of injury-induced regenerative states ^47^. This pattern may reflect a damage-associated epithelial phenotype distinct from classical serrated-pathway metaplasia. However, variation across cohorts and tumor locations, together with the lack of a demonstrated direct association with TP53 alterations, warrants a hypothesis-generating interpretation.

A major strength of this study is the integration of matched genomic and transcriptomic profiling with driver alterations, clonality, copy-number architecture, mutational signatures, and evolutionary timing in a clinically annotated cohort. This integrative approach complements mutation-focused studies by identifiying age-associated differences in genome architecture that may not be captured by conventional targeted sequencing approaches.

Key limitations include differences across cohorts in disease stage, sampling, treatment exposure, sequencing platforms, processing, and clinical ascertainment. While YoungCRC samples were all advanced stage, pretreated and in half of cases derived from metastatic tissue, Nunes et al as well as TCGA samples were mostly early stage, untreated and derived from primary tissue. Stratification of LO-CRC cohorts reduced statistical power, and age effects could not always be separated from tumor location or cohort. MASTER is not population-based, and residual technical heterogeneity may affect transcriptomic, mutational-signature, and microbial analyses despite adjustment and filtering.

## Conclusion

In conclusion, EO-CRC in the MASTER cohort largely resembles LO-CRC in its molecular characteristics. However, EO-CRC exhibits a more pronounced CIN phenotype, characterized by higher ploidy, more frequent WGD, HRD-like genomic scarring, increased clonality of TP53 mutations, and early chromosome 17 loss. Together with a higher proportion of clonal mutations, these findings suggest early genomic instability followed by clonal expansion and selection. EO-CRC also displays a distinct balance of mutational processes, with reduced age-associated SBS1 and increased contributions from SBS6, SBS8, SBS17, and SBS93. Overall, these findings do not support EO-CRC as a fundamentally distinct molecular entity but rather suggest that clinically selected EO-CRC cohort is enriched for genomically unstable, genome-doubled tumors with distinct evolutionary features.

## Supporting information

Supplementary results

## Data Availability

The bulk sequencing data generated in this study will be deposited in the The German Genome-phenome Archive (GHGA) soon and available upon request.

## List of abbreviations

APM: Antigen presenting machinery
CIN: Chromosomal instability
CMS: Consensus molecular subtype
DKTK: Deutsches Konsortium für Translationale Krebsforschung
EO-CRC: Early onset colorectal cancer
GSVA: Gene set variation analysis
HRD: Homologous recombination deficiency
LO-CRC: Early onset colorectal cancer
MSS: Microsatellite stability
MSI: Microsatellite instability
SBS: Single base substitution
TMB: Tumor mutational burden
WES: Whole exome sequencing
WGD: Whole genome doubling
WGS: Whole genome sequencing

## Declarations

### Ethics approval and consent to participate

The MASTER program was approved by ethics committees at all participating sites (Lead Ethics Committee Heidelberg, S-266/2011). Written informed consent was obtained from all participants.

### Availability of data and materials

The bulk sequencing data generated in this study will be soon deposited in the The German Genome-phenome Archive (GHGA) with the accession code XXXXXX.

### Authors’ contributions

EZ conceptualized and performed analyses, interpreted the data, and drafted the manuscript; SVA ran the metagenomic analysis and contributed to the writing of the manuscript. OS helped with analysis of clinical data. EB helped with the analysis. BK, RFJ, JS, MB, CHB, FK, TK, KSO, SL, UKeller, SS, UKeilholz, HG, DH, PH, SF acquired data and revised the manuscript. DPM, NB, AAH, UL and DB revised the manuscript. IJ acquired data, interpreted the data and revised the manuscript. DTB interpreted the data and revised the manuscript. MB conceptualized analyses, interpreted the data, drafted and revised the manuscript.

## Acknowledgements

We thank the NCT Heidelberg Sample Processing Laboratory and the DKFZ Next Generation Sequencing and Omics IT and Data Management Core Facilities for technical support. The MASTER program is supported by the NCT Overarching Clinical Translational Trial Program, the NCT Heidelberg Molecular Precision Oncology Program, and DKTK.

## Supplementary figures

**Suppl Figure 1.**
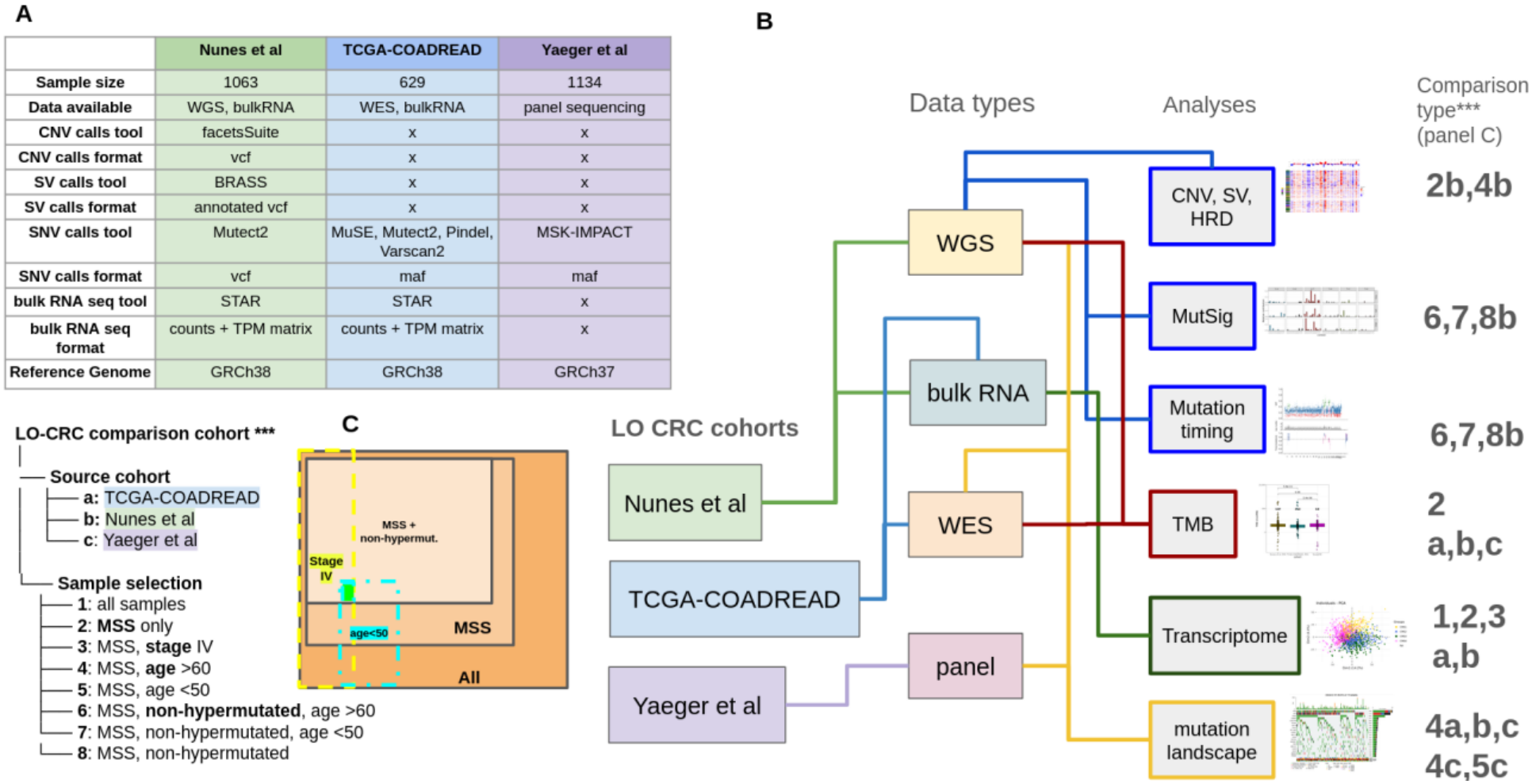
Analysis workflow. **A:** Table of available data from 3 LO-CRC comparison cohorts used in this study. **B:** Graphical representation of LO-CRC cohorts, data types, analyses and comparison types. Lines connect the types of data to each cohort and specific analysis the data was used for. Comparison types are explained in panel C. **C:** All comparison types used in this study. Source cohorts are labeled by letters and sample selection by numbers. On the right: a graphical representation of the sample selection in the LO-CRC cohorts.

**Suppl Figure 2.**
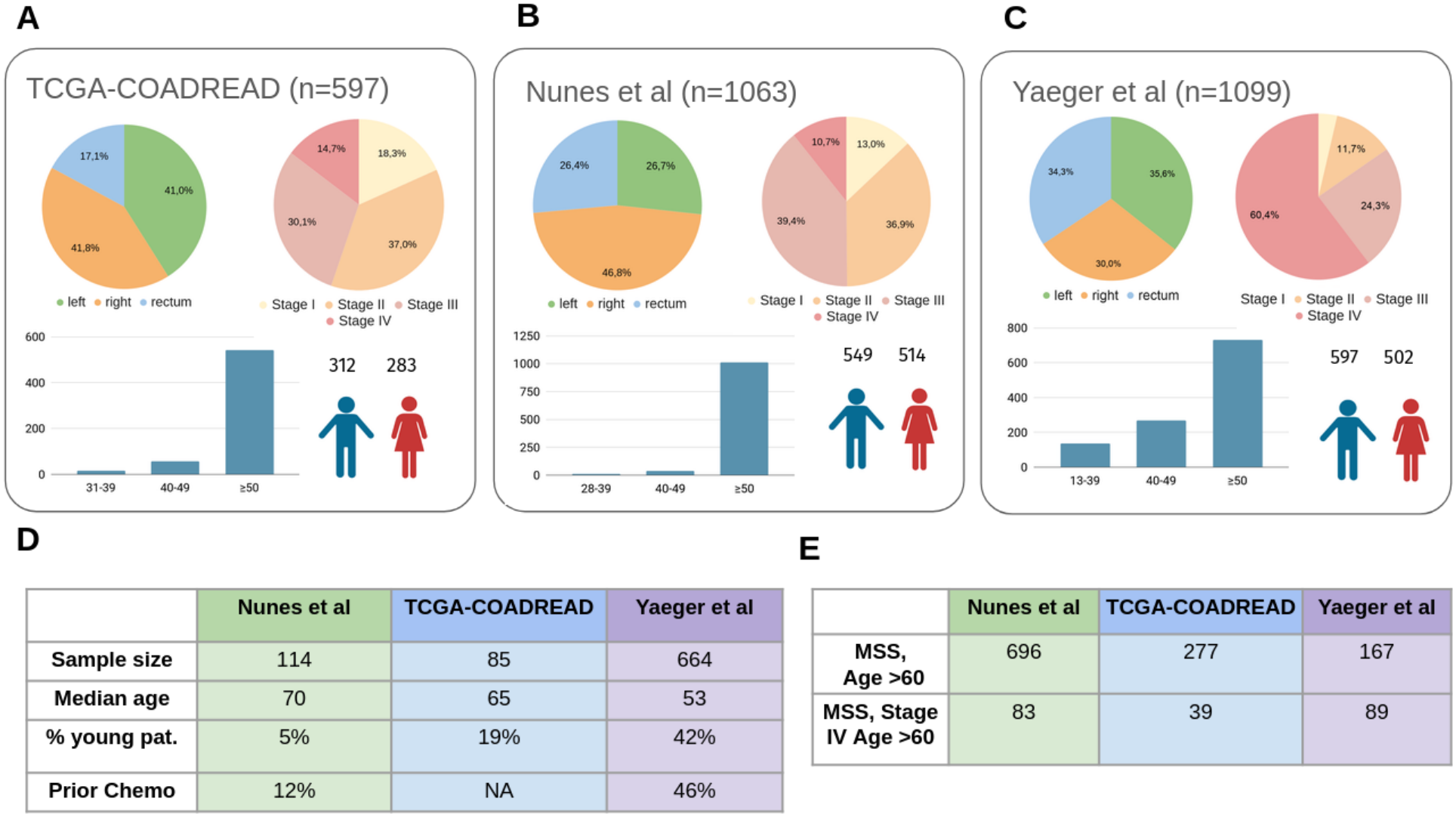
Summary of clinical data from public LO-CRC cohorts. **A:** Graphical overview of clinical data of the TCGA-COADREAD cohort. **B**: Graphical overview of clinical data of the Nunes et al cohort. **C**: Graphical overview of clinical data of the Yeger et al cohort. **D:** Summary of clinical data of Stage IV, MSS samples from the 3 LO-CRC cohorts. **E:** Number of patients for data subsets. Note: not all patients have all data types available.

**Suppl Figure 3.**
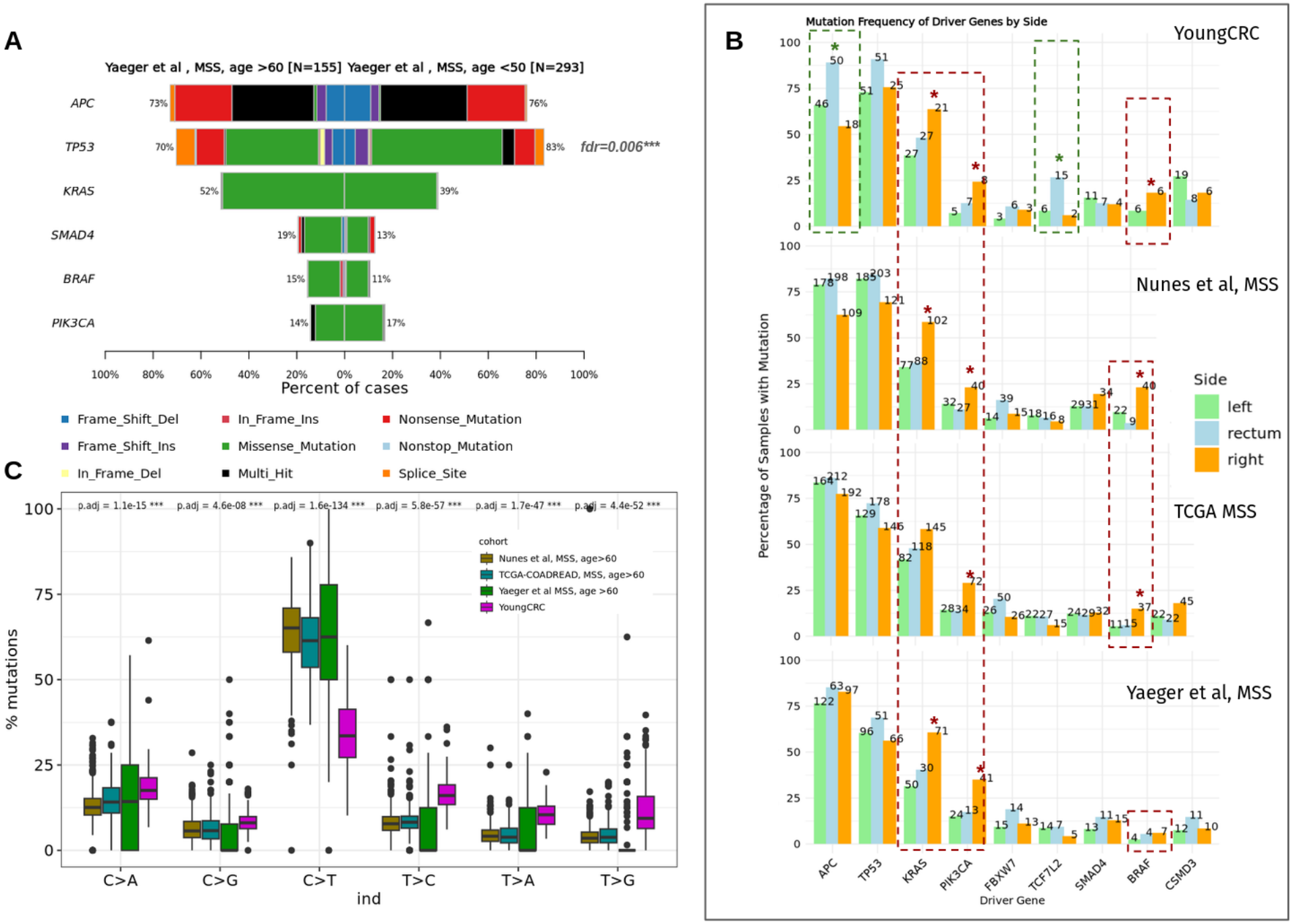
Mutational landscape analysis. **A:** Co-barplot of mutation abundances in selected CRC drivers stratified by age (age<50 vsage>60) within the Yaeger et al cohort. **B:** Mutation frequencies of CRC genes in all cohorts (MSS samples only) stratified by tumor side. Highlighted in red: Enrichment of BRAF, KRAS and PIK3CA in right colon cohorts, across cohorts. Highlighted in green: Enrichment of APC and TCF7L2 in rectum in YoungCRC only. **C:** Frequencies of different mutation classes in each cohort.

**Suppl Figure 4.**
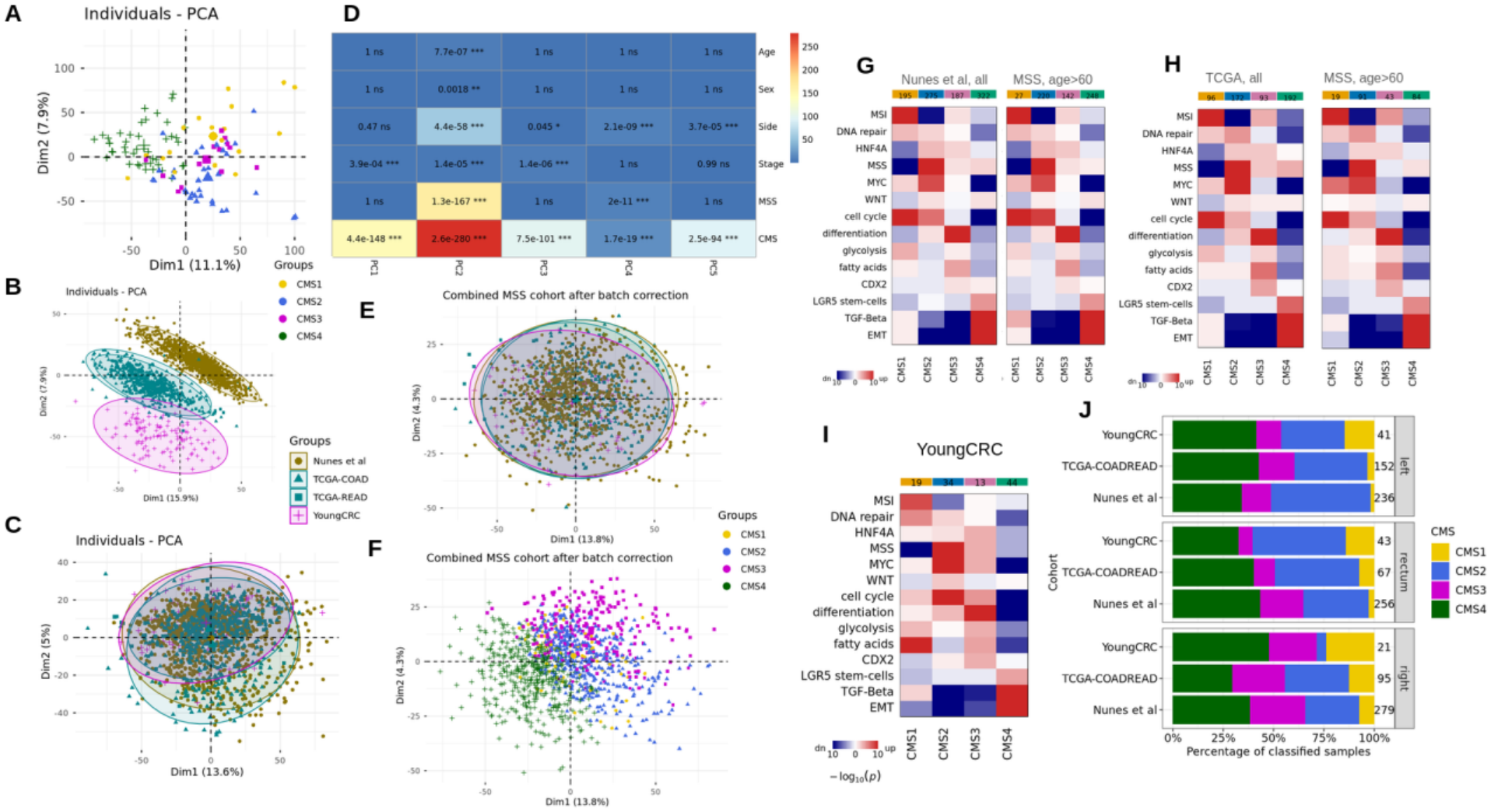
Integration of transcriptome data and CMS classification. **A:** PCA plot of bulk transcriptome of YoungCRC cohort. Samples are colored by CMS classification. **B**: PCA plot of combined trascriptome data of the 3 cohorts analysed (YoungCRC, TCGA-COADREAD, Nunes et al). Samples are colored by cohort. **C:** PCA plot of batch-corrected combined trascriptome data of the 3 cohorts analysed (YoungCRC, TCGA-COADREAD, Nunes et al). Samples are colored by cohort. **D:** Heatmap of negative log10 adjusted p-values of Anova type II between clinical variables and first 10 principal components of batch-corrected combined trascriptome from 3 cohorts. **E:** PCA plot of batch-corrected combined trascriptome data of the 3 cohorts analysed (YoungCRC, TCGA-COADREAD, Nunes et al), MSS samples only. Samples are colored by cohort. **F:** PCA plot of batch-corrected combined trascriptome data of the 3 cohorts analysed (YoungCRC, TCGA-COADREAD, Nunes et al), MSS samples only. Samples are colored by CMS classification. **G:** Heatmap of negative log10 p-values from gene set analysis (GSA) against 15 pre-selected CMS-informative gene sets in bulk transcriptome of Nunes et al cohort. **H:** Same as in G but for TCGA-COADREAD. **I:** Same as G and H but for YoungCRC cohort. **J:** Heatmap of relative expression for CMS template genes in YoungCRC cohort. Rows are genes and columns are samples.

**Suppl Figure 5.**
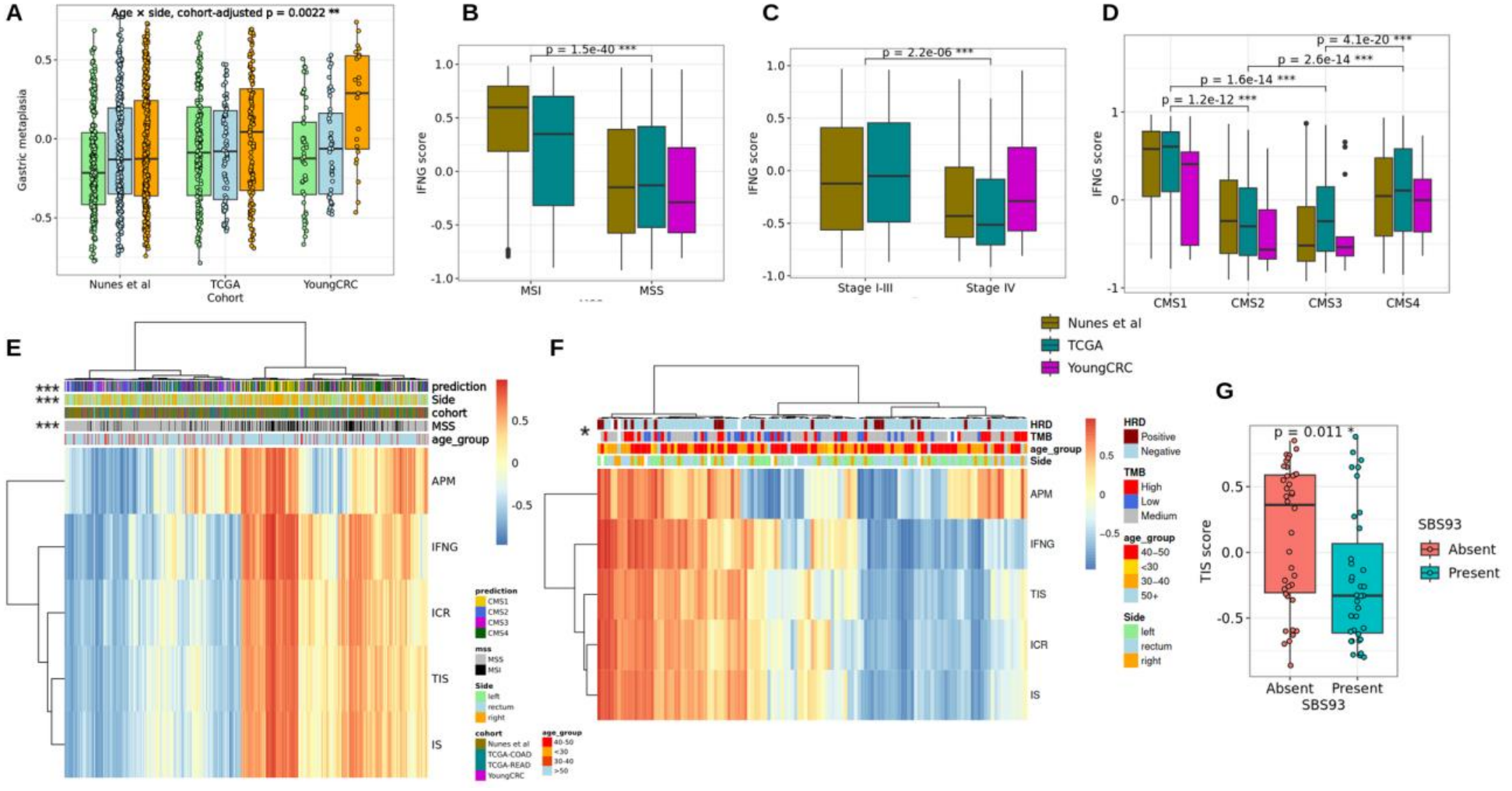
Inflammation and CRC-specific gene signatures. **A:** GSVA-based score of Gastric Metaplasia signature stratified by cohort and side. **B**: GSVA-based IFNG score of MSI vs MSS tumors stratified by cohort. **C:** GSVA-based IFNG score of stage IV vs stage I-III stratified by cohort. **D:** GSVA-based IFNG score of CMS1, CMS2, CMS3, CMS4 tumors stratified by cohort (MSS only). **E:** Heatmap of GSVA scores for 5 inflammation signatures in batch-corrected combined cohort (APM-antigen processing machinery, IFNG-interferon gamma, ICR-immunologic constant of rejection, TIS-t-cell infiltration and IS-immune infiltration). Samples are annotated by CMS, MSS status, side, cohort, and age-group. **F:** Heatmap of GSVA scores from 5 different immune-signatures in the YoungCRC cohort. Samples are annotated by age group, HRD status, TMB status, sample type and side. **G:** GSVA-based T-cell infiltration score in samples with and without SBS93 signature (YoungCRC only).

**Suppl Figure 6.**
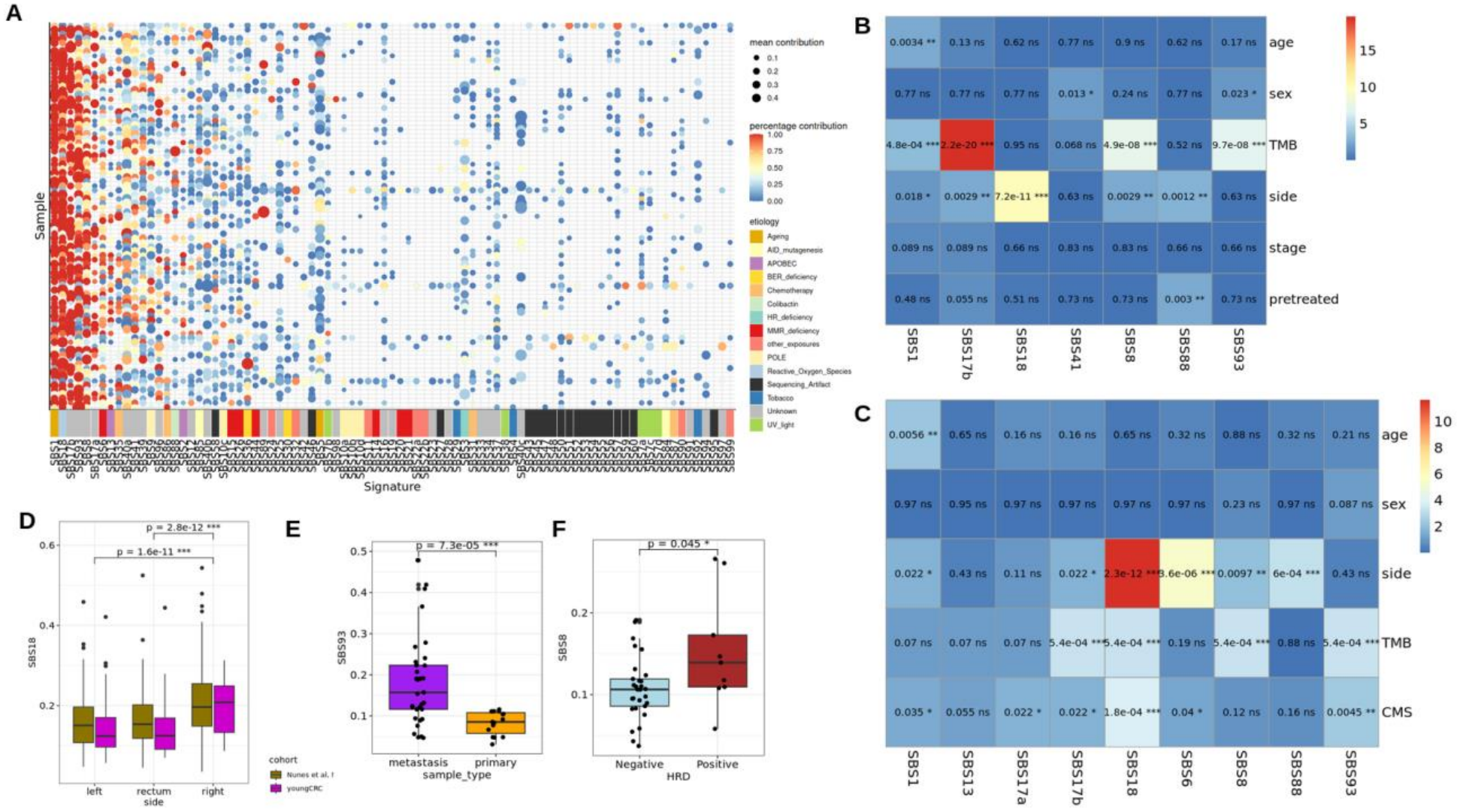
SBS signatures analysis. **A:** Dotplot of bootstrapped signature contributions per sample (y-axis) and cosmic SBS signature (x-axis). Signatures are sorted by prevalence and annotated by etiology. **B:** Heatmap of negative log10 adjusted p-values of Anova type II between clinical variables and signature contribution for the Nunes et al cohort. **C**: Same as in B but for both cohorts (YoungCRC and Nunes et al, MSS), adjusted for cohort effect. **D:** SBS18 contribution stratified by cohort and tumor side. P-value is derived from Wilcoxon test and is not-adjusted. **E:** SBS93 contribution in metastatic vs primary samples. P-value is derived from Wilcoxon test and is not-adjusted. **F:** SBS8 contribution in HRD-positive vs HRD-negative samples. P-value is derived from Wilcoxon test and is not-adjusted.

**Suppl Figure 7.**
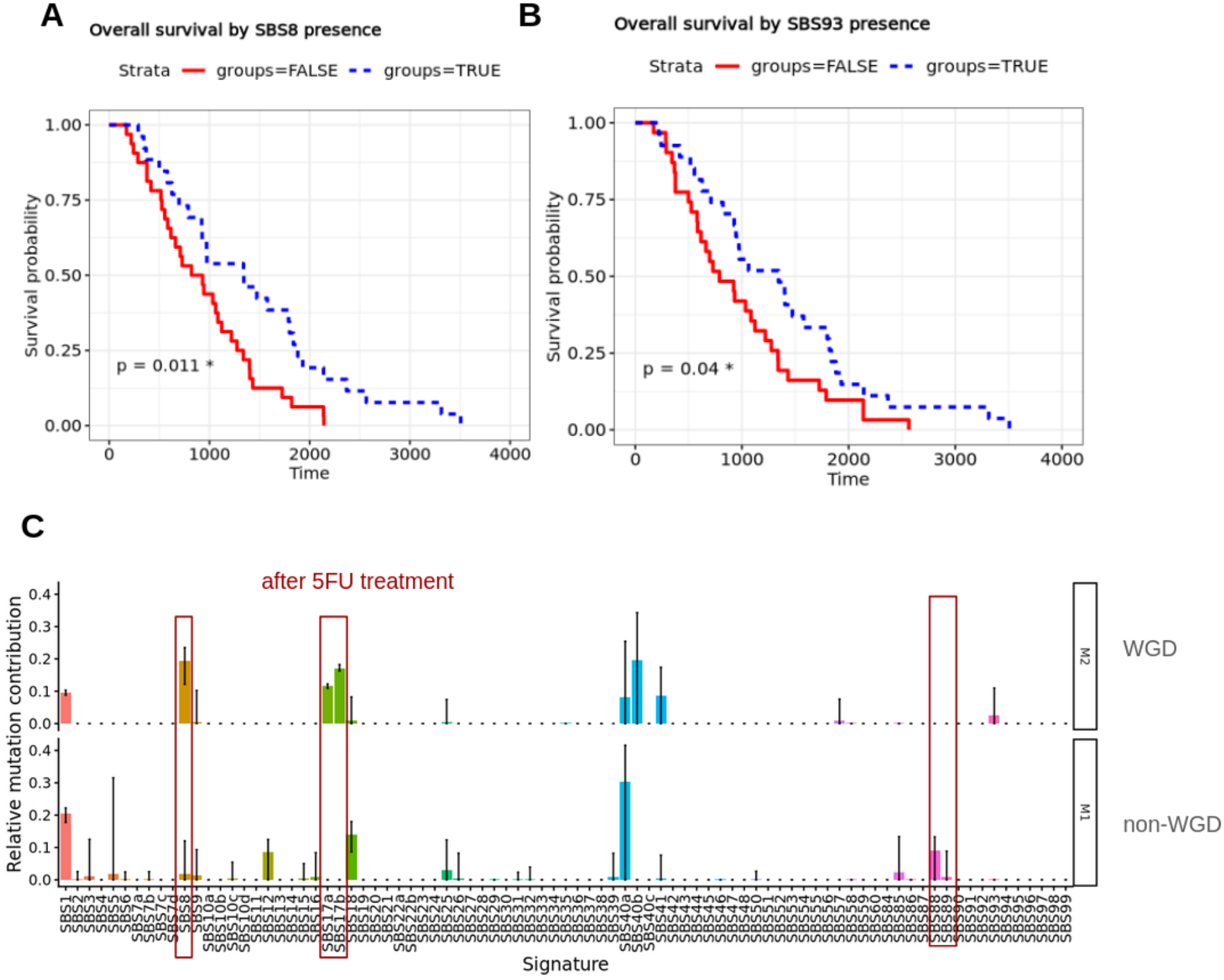
SBS signatures analysis. **A:** Kaplan – Meier plot of overall survival YoungCRC cohort, stratified by presence of SBS8. **B:** Same as in A but for SBS93. **C:** Barplot of SBS contribution in one patient with 2 longitudinal samples (M1 and M2, 4 years apart). Highlighted in red are relevant shifts.

**Suppl Figure 8.**
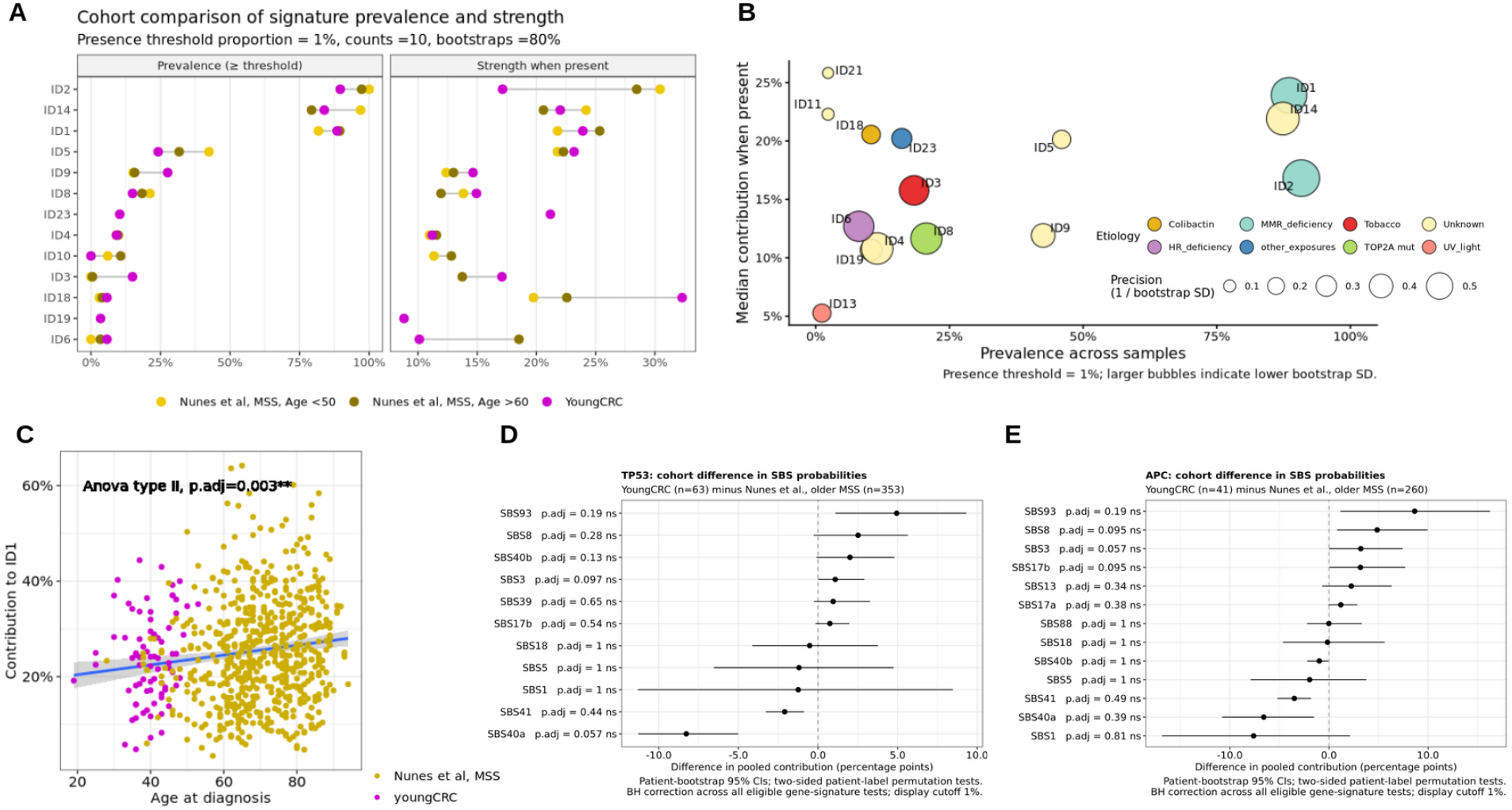
Mutational signature analysis. **A:** Dotplots comparing the prevalence and median contribution (here strenght) of selected indel signatures across cohorts and age groups (Nunes et al, MSS, non -hypertmutated age>60 and age <50). **B**: Dotplot of prevalence across samples vs median contribution per sample of cosmic indel signatures in YoungCRC cohort (WGS only). Dot sizes are inversely proportional to the median bootstrap SD (the larger the dot, the more robust). Dots are colored by known etiologies (adapted from the cosmic website). **C:** Correlation plot of ID1 contribution vs age at diagnosis in both cohorts (MSS, non-hypermutated). **D:** Cohort differences in SBS signature contributions to APC mutations. Points show differences in pooled signature contribution between YoungCRC and the MSS Nunes et al cohort (YoungCRC minus Nunes), expressed in percentage points; horizontal lines indicate patient-bootstrap 95% confidence intervals. Signatures are displayed if their contribution is ≥1% in either cohort. Labels report Benjamini–Hochberg-adjusted p-values from two-sided patient-level permutation tests, corrected across all eligible gene–signature comparisons. **E:** Same as in C but for TP53.

**Suppl Figure 9.**
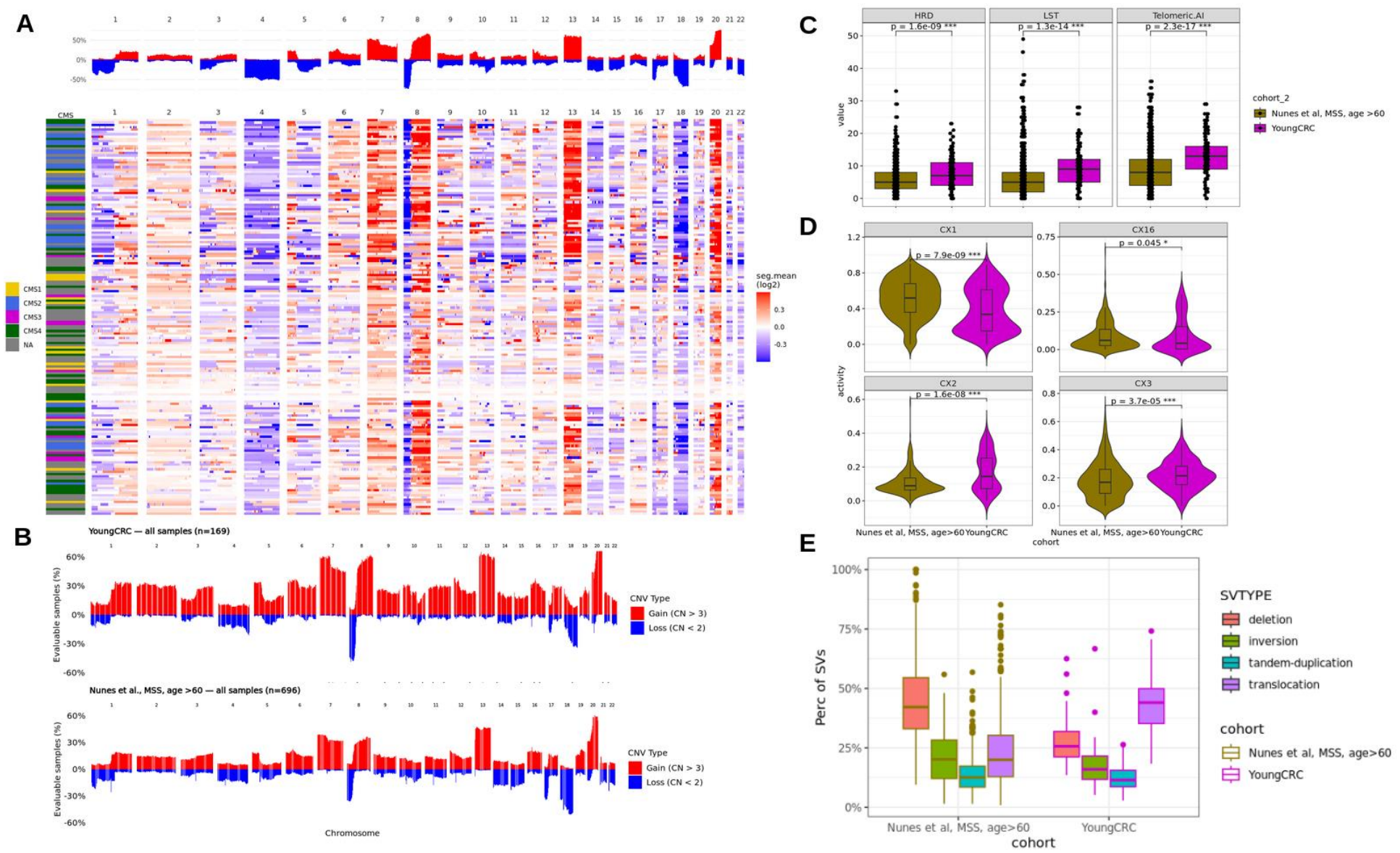
CNVs and chromosomal instability scores. **A:** Heatmaps of log2 mean value computed by Ascat per chromosome bin of the youngCRC cohort. Blue are losses and red are gains. On top: barplot of loss/gain frequencies (% of samples with a loss/gain in the specific bin based on log2 value). Samples are annotated by CMS classification.**B**: CNV frequency plot. Red bars represent percentage of samples with gains (cn >3) in the specific chromosomal region (bin). Blue bars represent percentage of samples with losses (cn <2) in the specific chromosomal region (bin). All samples are plotted. Neutral samples are included. Upper panel: YoungCRC, Lower panel: Nunes et al, MSS, age>60. **C:** Telomeric AI (allelic imbalance), LST (large-scale transitions) and HRD-LOH score as computed by scarHRD and stratified by cohort. **D:** Activity scores for 4 CIN signatures stratified by cohort. **E:** Percentage of different SV classes within both cohorts.

**Suppl Figure 10.**
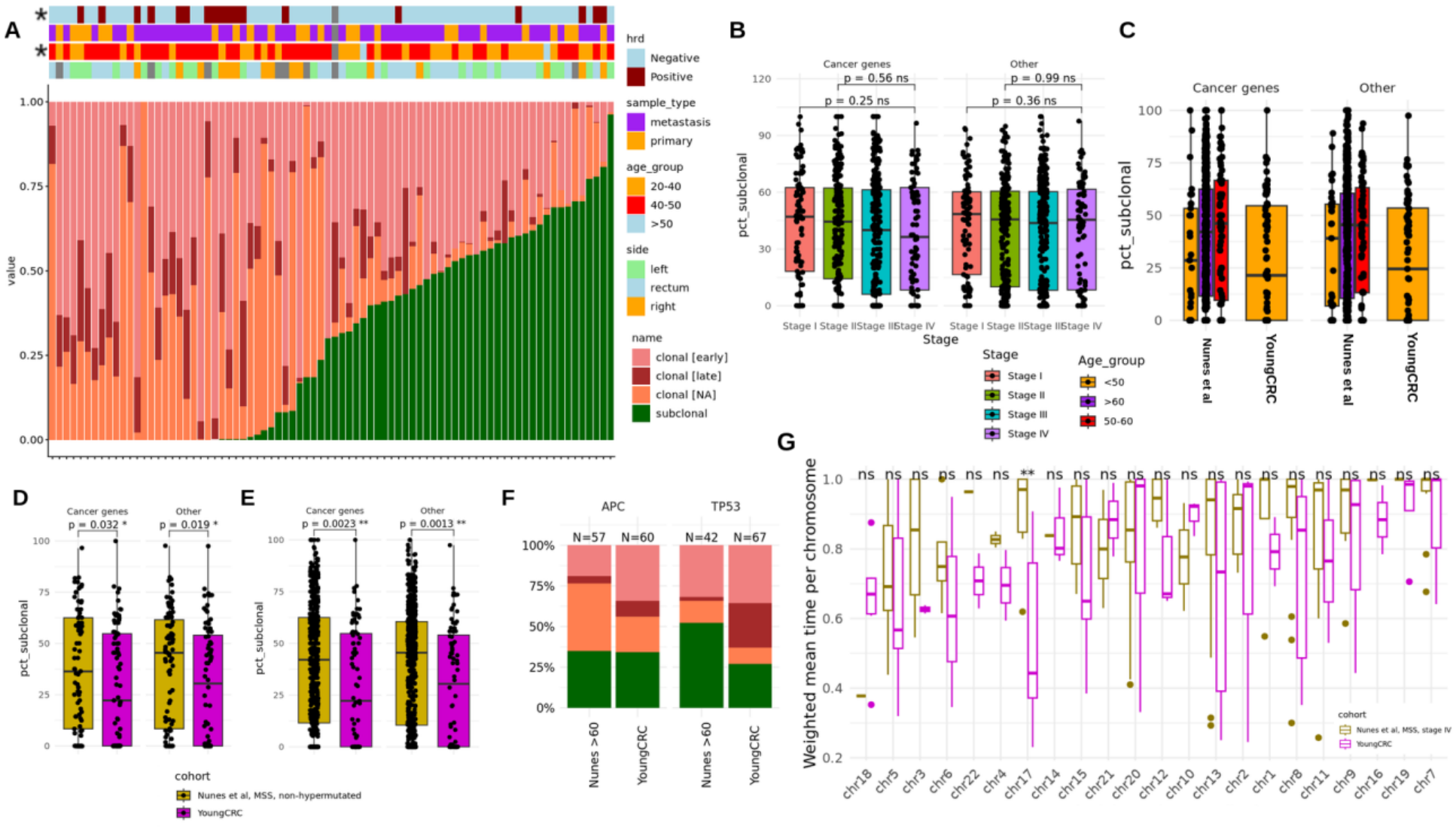
Mutation timing analysis. **A:** Stacked barplots of mutation classes (clonal early, clonal late, clonal NA and subclonal) for all called SNVs and each sample in the Young CRC cohort. Samples are annotated by hrd status, sample type, age group and side. **B**: Patient-wise percentage of subclonal SNVs affecting cancer genes (left) or other genes (right), stratified by tumor stage. **C:** Patient-wise percentage of subclonal SNVs affecting cancer genes (left) or other genes (right), stratified by cohort and age_group. **D:** Same as in C but stratified by cohort only. **E:** Same as in D but restricted to stage IV samples. **F:** Stacked barplots showing proportions of clonal-early, -late, -NA and subclonal SNVs affecting TP53 and APC in Nunes et al cohort (MSS, non-hypermutated, Stage IV) vs YoungCRC. **G:** Boxplots of relative timing of CNVs affecting at least 25% of respective chromosome stratified by cohort.

**Suppl Figure 11.**
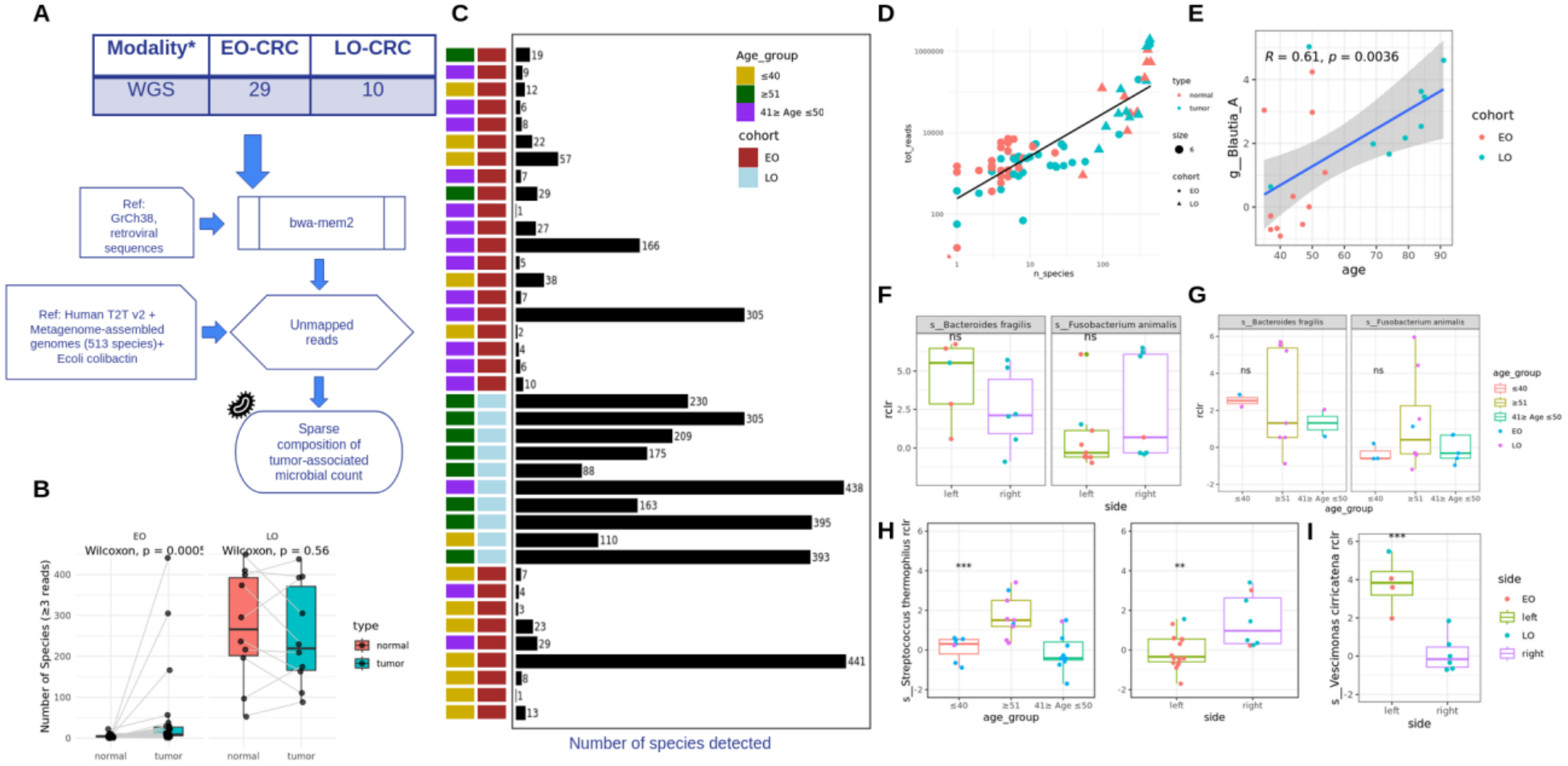
Metagenomic analysis. **A:** Flowchart of the metagenomic analysis. **B**: Number of detected bacterial species in tumor vs normal samples in both cohorts. **C:** Number of detected baterial species by sample. Samples are annotated by age group and cohort. **D:** Correlation plot of number of bacterial species detected vs total number of reads mapping to MAGs. Dots are colored by cohort and sample type. **E:** Relative abundance (rclr - robust centered log ratio) of Blautia_A genus vs age of diagnosis**. F:** Relative abundance (rclr - robust centered log ratio) of two CRC associated species: Fusobacterium animalis and Bacteroides fragilis by side**. G:** Same as in F but for age group. **H:** Relative abundance (rclr) of the species Streprococcus thermophilus by age group (left) and side (right). **I:** Same as in H but for the species Vescimonas cirricatena.

