## Supplementary results for "Integrated genomic and transcriptomic profiling of advanced early-onset colorectal cancer"

### Mutational signature probability analysis

Furthermore, we compared mutation-level probabilities of attribution to individual SBS signatures between the YoungCRC and LO-CRC cohorts using the SigProfiler framework. No statistically significant differences were observed for *APC* and *TP53*, although mutations in YoungCRC showed numerically higher attribution probabilities for SBS93 and SBS8 (Fig S8D,E). In contrast, significant differences were identified in several other genes such as TCF7L2, BRAF, SMAD4 and CSMD3. Overall, mutations in the analyzed genes were still predominantly attributed to SBS1 and SBS18 in both cohorts. Nevertheless, the higher attribution probabilities for SBS8, SBS17, and SBS93 suggest differences in the relative contributions of mutational processes between cohorts.

### Metagenomic analysis

Whole-genome sequencing data from 29 primary tumors of the YoungCRC cohort and 10 primary tumors from a LO-CRC cohort sequenced at Charité [1] were used for metagenomic analysis (Fig S11A), according to methods based on The Cancer Microbiome Atlas [2] with a few changes as described in the Methods. These analyses are presented as exploratory and hypothesis-generating. Robust statistical inference was limited by small sample size and processing batch effects ; therefore, the observed microbial enrichments should be interpreted as descriptive trends rather than definitive associations. The primary aim was to assess the detectability and transferability of previously reported human microbiome-derived taxa in the datasets.

Unmapped reads (technically, non-human reads) were mapped to metagenome assembled genomes (MAGs) generated from country-specific human gut microbiome datasets to maintain consistency with geographic population composition and minimize bias of the YoungCRC and LO-CRC cohort. Despite similar processing pipelines, a pronounced batch effect was observed between the 2 cohorts. LO-CRC cohort had a substantially higher proportion of unmapped reads mapping to MAGs (median ~5%) than samples from YoungCRC (median ~0.002%. The YoungCRC cohort contained approximately $10^8$ unmapped reads per sample, resulting in a median of 1903 reads mapping to MAGs (range: 57-1462412). In contrast, although the LO-CRC cohort contained fewer unmapped reads overall (~$10^7$ reads per sample), the median number of reads mapping to MAGs were markedly higher, that is 31042 reads, ranging from 3884 to 1979742 reads. A bacterial species or genus was considered detected if at least 3 reads mapped to its MAG. In Young-CRC the number of species detected in tumor was significantly higher than the number detected in matched blood samples (paired Wilcoxon test, $p = 0.00053$). This difference was not observed in the LO-CRC cohort as the control used here was normal adjacent tissue from the colon (Fig S11B). Across both cohorts, the number of detected species correlated strongly with the number of reads mapped to MAGs (Fig S11D). LO-CRC had a median of 219 species detected in the tumor while YoungCRC a median of 9 species, however with a much larger variance (Fig S11C). The number of species was not significantly associated with tumor side, although a trend to higher numbers was observed in left colon of both cohorts, especially in rectal samples in YoungCRC (limited interpretation in LO-CRC by the low number of left-sided samples, n=2). Statistical testing of differences in microbe abundances between cohorts, age groups, and sides was limited by the low number of samples. Differences between side and age might be driven by batch-effects of the cohort and only species detected in at least 5 samples per condition were evaluated. Both *Bacteroides fragilis and Fusobacterium nucleatum,* which have previously been associated with CRC [3] were detected in both cohorts but did not show significant age or side specific differences (Fig S11F,G). *Bacteroides fragilis* was found in 13%, Fusobacterium in 34% of the EO-CRC tumor samples. Among genera associated with CRC, only Prevotella showed a clear tumor enrichment with 17 samples (60%) having reads mapping to it. Left-sided tumors had higher abundances ($p.adj<0.1$) of species previously isolated from, or commonly detected in, the human gut microbiota, including *Faecalibacterium prausnitzii_F*, *Bacteroides eggerthii*, *Hominimerdicola aceti*, *Alistipes communis* and *Phocaeicola plebeius_A* (also known as *Bacteroides plebeius*)In contrast, right-sided tumors showed a mixed profile containing oral anaerobic species *Prevotella nigrescens* and the pathogenic species *Parvimonas micra* which is shown to be enriched in CRC samples across different geographical regions. *Streptococcus thermophilus* showed a significantly higher abundance in patients with age >50 and in right-sided tumor along with *Streptococcus sp001813105* (Fig S11F,G), while *Vescimonas cirricatena* (NCBI taxa Oscillibacter sp. CAG:241_62_21) was significantly enriched in left-sided tumors (Fig. S11H,I). The relative abundance of the genus *Blautia* was positively associated with age ($p.adj=0.006$, Fig S11E), while the genus *Acetatifactor*, *Suilimivivens, Bacteroides* and *Streptococcus*. had a higher abundance in right-sided samples. Other genera positively associated with age was Alistipes, however with no significance. These taxa are all poorly characterized anaerobic genera detected in the human gut microbiome rather than classical colorectal cancer associated pathogens. Their high abundance may therefore represent ecological differences between the proximal and distal colon rather than a direct tumor-promoting role. These associations were based on a limited number of samples and were strongly influenced by batch effects and variable microbial read recovery. Therefore, the identified taxa should be regarded as hypothesis-generating candidates that warrant validation in larger, uniformly processed cohorts.


1. Uhlitz, F. *et al.* Mitogen-activated protein kinase activity drives cell trajectories in colorectal cancer. *EMBO Mol. Med.* **13**, EMMM202114123 (2021).
2. Dohlman, A. B. *et al.* The cancer microbiome atlas: a pan-cancer comparative analysis to distinguish tissue-resident microbiota from contaminants. *Cell Host Microbe* **29**, 281-298.e5 (2021).
3. Wong, S. H. & Yu, J. Gut microbiota in colorectal cancer: mechanisms of action and clinical applications. *Nat. Rev. Gastroenterol. Hepatol.* **16**, 690–704 (2019).
