## Supplementary methods for "Integrated genomic and transcriptomic profiling of advanced early-onset colorectal cancer"

### Exome, genome, and bulk RNA seq sequencing

DNA and RNA from tumor and DNA from matched blood samples were isolated using AllPrep Mini or Universal Kits (Qiagen). After library preparation (SureSelect Human All Exon V5 and V5+UTR, Agilent; TruSeq RNA Sample Preparation kit V2, Illumina), whole-exome and RNA-paired-end sequencing (2 × 151 bp; 2 × 101 bp) was performed with various HiSeq instruments (e.g. HiSeq 2500 and HiSeq 4000; Illumina).

### Exome, genome and bulk RNAseq data processing

*Fastq* files were mapped using *bwa-mem and bwa-mem 2* algorithm (version 0.7.17 and 2.2.1) onto the GRCh38 genome (GRCh38.d1.vd1, primary assembly with decoys and viral sequences). In case of RNA-seq data, alignment and gene expression quantification were performed with salmon (version 1.10.3, transcriptome version: GENCODE v36). Counts were normalized to gene length (TPM) and log-transformed for visualization. To compare gene expression between samples (for example, in a boxplot) counts were “variance stabilized” via vst transformation using the DeSeq2[1] package in R.

### Retrieval of public datasets

Late-onset CRC datasets used in this study were retrieved from the GDC database and ENA archive (European Nucleotide *Archive*). The TCGA dataset included 629 cases from the TCGA-COAD and TCGA-READ cohort. Curated clinical data was extracted from cBioPortal (https://www.cbioportal.org/study/summary?id=coadread*tcga).* Complete clinical data was available for 597 patients (MSS, stage, side, overall survival, sex, age, diagnosis). No purity nor ploidy estimates as well as no allele-specific CNV calls were publicly available for both TCGA-cohorts. Masked maf files from exome sequencing were used for SNV analysis. Maf files were available for 583 patients (616 samples). A count and TPM matrix was created from star counts tsv files. A total of 416 patients (448 samples) for TCGA-COAD and 164 patients (167 samples) for TCGA-READ were analyzed (n_patients=581, n_samples=615).

The second cohort, from Nunes et al 2024 [2] included 1063 WGS samples. The files provided were 880 vcf files for somatic mutations ,1063 files for allele-specific CNV calls, 1063 files for SV calls, a count matrix (1063 samples) and a TPM matrix (1063 samples).

The third cohort from Yaeger et al 2018 [3] on metastatic colorectal cancer was retrieved from cbioportal (https://www.cbioportal.org/study/summary?id=crc_msk_2017). Here we used only masked mafs (1134 samples from 1099 patients).

#### SNV, CNV and SV calling

Aligned exome and genome data was passed through a somatic variant calling pipeline. Somatic SNPs and short indels were detected by the *Mutect2* [4] algorithm using in-house panels of normals. Gemline SNVs were called with Gatk4 HaplotypeCaller [5] . The resulting vcf files from Mutect2 and Gatk4 HaplotypeCaller were annotated via *vep* (version 109). In the germline analysis, only variants classified as likely pathogenic or pathogenic by ClinSig [6] were processed. Somatic variants were filtered by dkfz filter (https://github.com/DKFZ-ODCF/DKFZBiasFilter). CNVs were computed with *Ascat* [7] (*v*3.2.0*),* using both exome and genome data. Ploidy and purity was estimated both with Ascat and Battenberg [8] (for WGS). SV were called with BRASS (https://github.com/cancerit/BRASS). BRASS was run with the same parameters as described in Nunes et al.

#### Mutational and CIN signatures

Mutational signatures were extracted de-novo with Sigprofiler extractor [9] from both WES and WGS (minsig=2, max_sig=10). Fitting to the cosmic catalogue (version 3.4) was performed with the MutationalPatterns [10] package (fit_to_signatures_bootstrapped() with 50 bootstraps) and Sigprofiler [9] . In this case, only WGS data was used (EO-CRC + Nunes et al). The signatures were grouped by etiology based on the description on the cosmic website. In addition to SNV signature, also indel signatures were fitted to the cosmic catalogue in the same manner. A signature was labeled as present if it made up for at least 10 mutations and 1% of the the total mutations (with at least 80% consistency across bootstraps) of a sample.

For each CRC driver gene represented by at least five patients in each cohort, we compared pooled SBS signature contributions, calculated by summing mutation-level signature probabilities, which were estimated with SigprofilerAssignment [11] and normalising by the total probability mass across shared signatures. Cohort differences were expressed as YoungCRC minus Nunes cohort contributions, with 95% confidence intervals estimated from 2,000 bootstrap resamples of patients. Two-sided significance tests permuted cohort labels at the patient level, using exact enumeration when feasible or 9,999 Monte Carlo permutations with a +1 correction. Resampling entire patients preserved the dependence among mutations from the same individual and avoided treating mutations as independent biological replicates. P-values were adjusted using the Benjamini–Hochberg procedure across all eligible gene–signature comparisons.

CIN signatures were extracted and classified with CINSignatureQuantification [12] .

#### Mutation Timing analysis

Mutation timing analysis was adopted from Gerstung et al 2020 [13] . Timing of SNVs and CNVs were computed with MutationTimeR (https://github.com/gerstung-lab/MutationTimeR) on WGS data only, as WES data is not supported for this scope. As input for MutationTimeR we used CNV calls, purity and ploidy estimates and SNV calls as well as inferred subclonal distributions computed with sciClone [14] . MutationTimeR was run with 100 bootstrapping samples. The analysis was restricted to MSS samples and non-hypermutated samples (n=680). For SNV clonality analysis we used only variants with annotated impact of ”MODERATE” or ”HIGH”.

#### Transcriptome analysis

The count matrices from 3 different cohorts were combined, vst normalized and batch corrected with limma::removeBatchEffect [15] . The model included batch and sex as the unwanted source of variation, while retaining signal explained by **age at diagnosis, MSI status, stage and side** through the design. PCA analysis was performed before and after batch correction to assess the differences. PCA was run on the top 25% most variable genes.

CMS caller [16] was ran on count matrices with nPerm=100 and fdr threshold=0.05. Transcriptome scores form literature and MsigDB computed with GSVA on vst transformed and batch-corrected counts. Inflammation scores included: a 6-gene T-cell signature from Danaher et al. [17] , a 6-gene

IFNG signature from Ayers et al [18] , an 18-gene immune signature from Ayers et al. [18], a 7-gene APM (Antigen processing machinery) signature from Senbabaoglu et al. [19] and a 20 ICR (Immunologic Constant of Rejection) gene signature from Roelands et al. [20] . CRC signatures analysed included several signatures from relevant CRC papers [21–23]

. IBD signature included 13 genes from Perez et al [24] .

#### Metagenomic analysis

The young CRC cohort was recruited in Germany; therefore, it was important to quantify the non-human reads to represent the microbiome from Germany geography to keep environmental and dietary factors. Two studies: Zeller[25] and Wirbel [26] carried out metagenome sequencing of CRC [N=60] and normal [N=60] patients. Geographically specific microbiome MAGs were established using previous strategies applied for rumen and human microbiome MAGs in this analysis. The approach involved reconstructing bacterial contigs/scaffolds from metagenomic reads, binning them, grouping based on species-level inter-sample genomes, and finally generating non-redundant assemblies. Initially, metagenome assembly was applied separately to each sample using metaSPAdes from SPAdes genome assembler v4.0.0 for paired-end reads and MEGAHIT v1.2.9 for single-end reads. Each single-sample assembly was subsequently subjected to metagenomic binning, utilizing tetranucleotide frequency and contig abundance with MetaBAT2 v2.17. This process generated a total of 11781 bins, which were aggregated and dereplicated using dRep v3.5 6. For dereplication, the default options were applied to ensure bins retained both completeness $\geq 75\%$ and contamination $\leq 25\%$, as assessed by CheckM v1.2.3 7. This process yielded 508 dereplicated Metagenome Assembled Genomes (MAGs). The taxonomic classification of all MAGs was conducted using GTDB-Tk v2.4.0 8 and among these, 500 MAGs were identified at the species level.

After mapping, the bam files from WGS data were used to extract the “non-human” unmapped reads using samtools v 1.20. From the YoungCRC WGS cohort only 29 primary samples were used as other tissues / organs beside colon were not informative for the analysis. As comparison we used another, standard-onset CRC cohort from the same facility which included 10 patients of mostly older age (8 above age 50). This cohort has been previously analysed by Uhlitz et al [27] . We extracted unmapped paired-end reads and single-end reads. These bam files were already mapped to the human genome 38 and viral genomes suspected to be present during human samples sequencing. WGS samples were spiked with phi174X sequences. To avoid false positives, the reference index included 508 MAGs along with the T2T human genome [GCF_009914755.1 T2T-CHM13v2.0] and phi174X. The “non-human” unmapped reads were mapped to the reference genomes using salmon v1.10.3. The merged count table was analyzed using custom R scripts. The rows with zeros in all the columns/samples were removed, and the counts were normalized for library size [relative abundance] and across samples [robust CLR]. Since the data was sparse, no statistics could be carried out.
